# Estimating the impact and cost-effectiveness of live-attenuated influenza vaccination programmes in children in Australia

**DOI:** 10.64898/2026.11.29.26369238

**Authors:** Tiffany Leung, Eliran Boksenbojm, Isaac J Stopard, Patrick Abraham, Alys R Young, Katharine L Senior, Ruarai Tobin, Michael J Plank, Kathryn Glass, Nick Golding, Allen C Cheng, Kristine Macartney, Bette Liu, James M McCaw, James G Wood, Angela Devine, Oliver Eales, Freya M Shearer, Alexandra B Hogan

## Abstract

The introduction of school-based influenza immunisation programmes using intranasal live-attenuated influenza vaccines (LAIV) is being considered in Australia to complement existing programmes. In this work we project the health impact and cost-effectiveness of LAIV strategies in children using a multi-team mathematical modelling analysis. For an LAIV programme in primary school children, assuming 60% coverage and 65% effectiveness against hospitalisation, we estimate median reductions in hospitalisations of 40–45% in the target age groups and 4–8% in non-target age groups across two modelling teams. The impact is projected to approximately double if secondary school students were also vaccinated, and small if delivered only to preschool-aged children. Results indicate that primary and secondary school LAIV programmes would be cost-effective at a willingness-to-pay threshold of $50,000/QALY gain. Programmes targeted only to preschool-aged children are unlikely to be cost-effective. Our findings suggest school-based LAIV programmes could avert substantial population-level influenza-associated health burden.

## 1 Introduction

Seasonal influenza can cause serious illness and place a substantial annual burden on healthcare systems. In temperate regions the virus exhibits seasonal transmission dynamics, with infection levels and clinical burden typically peaking over winter months. The World Health Organization recommends annual influenza vaccination to reduce the burden of influenza and mitigate its impacts on health systems [1]. Due to gradual changes in influenza virus strains over time, allowing the virus to evade host immunity (known as “antigenic drift”), vaccines need to be regularly updated (usually each year) [2]. Influenza vaccine effectiveness (VE) is highly variable year-on-year, and one factor driving this variability is how closely strains included in the vaccine that year/season match those circulating in the community [3]. Protection against medically-attended illness for standard injectable inactivated influenza vaccines (IIV) generally ranges from 40–60%, while protection against more severe outcomes such as hospitalisation is higher, at around 50–70% [3, 4]. Because not all infected individuals develop symptoms, and surveillance focuses on identifying symptomatic cases, protection against acquisition of infection is more challenging to estimate and not commonly measured [5].

Many countries recommend that all individuals (with the exception of very young children) are vaccinated annually against influenza, alongside targeting groups at highest risk of severe outcomes or complications due to infection. For example, the Australian Technical Advisory Group on Immunisation advises that all people aged 6 months and older are vaccinated, with free vaccination for children aged 6 months to under 5 years, adults aged 65 years and older, and other risk groups provided by the National Immunisation Program [6]. Internationally, programmes targeting school children have also been implemented in some countries, with the goal of achieving both direct and population-level (indirect) benefits. Under such a programme children who receive the vaccine would have greater protection against influenza, improving health outcomes, and reducing school absenteeism. A programme in school children would also be expected to reduce transmission in the general population due to the key role that children play in influenza transmission [7, 8], thereby providing indirect protection to those in higher risk groups such as older adults and very young children. School-based vaccination programmes have gained traction in the past 5–10 years due to the availability of intranasally delivered live-attenuated influenza vaccines (LAIV), which offer a less invasive delivery option compared to standard injectable vaccines.

School-based LAIV programmes have been implemented or piloted in some Northern Hemisphere countries, most notably in the United Kingdom [9, 10], where a stepwise rollout was implemented from 2013–14 onwards. Findings from the pilot programme in the United Kingdom have shown that vaccination of primary school children with LAIV was associated with significant reductions in general practice (GP) presentations for influenza-like illness (ILI) and influenza hospitalisations in children in the targeted age groups [11, 12]. Furthermore, the LAIV programme has been associated with population-level health benefits, with observed reductions in GP presentations for ILI attributed to the programme. The odds of GP consultations for ILI were observed to be 63% (95% CI 10–84%) lower in individuals older than 17 years for the 2015–16 influenza season in the LAIV pilot area relative to the non-pilot area [9], with LAIV uptake of 58% in primary school children aged 5–*<*11 years in the pilot areas [9]. For the 2024–25 influenza season in the UK, the national LAIV programme included all primary school children aged 4–11 years, as well as secondary school children aged 11–16. Data from that season indicated seasonal influenza vaccine uptake (total across LAIV and IIV) of approximately 55% in primary school children, with around 45% uptake in secondary school children [13].

However, the potential health impact and cost-effectiveness of a school-based LAIV programme in other settings, such as in Australia where LAIV only became available in 2025, is unknown. Mathematical modelling is a useful tool for quantifying and comparing the potential impacts of alternative vaccination strategies, including direct and indirect effects. A multi-model exercise, where multiple modelling teams address the same research question, has additional benefits beyond a single model analysis, because it is better able to capture the variation and uncertainty in model outcomes resulting from different (and equally plausible/reasonable) modelling assumptions and approaches. More faithful representation of the variation and uncertainty in model-based evidence supports better policy decisions [14–17]. Multi-model exercises have been used extensively in public health decision-making, including to support policy decisions for COVID-19, malaria, dengue, and tuberculosis [14–17].

In early 2025, in consultation with policy partners the Australia–Aotearoa Scenario Modelling Hub designed a multi-model analysis focused on projecting the potential impact of LAIV programmes targeting children in Australia. Two modelling teams — from UNSW Sydney (UNSW) and the University of Melbourne (UoM) — each undertook an independent analysis to address the question “What are the potential health impacts of a school-based LAIV programme in Australia?”. Modelling teams quantified impact in terms of averted infections, cases, hospitalisations, and deaths for a range of LAIV programmes targeting preschool-aged, primary school, and secondary school children. A third team of health economists used these model outcomes as inputs for a cost-effectiveness analysis. Health impact and cost-effectiveness were compared across different combinations of assumed LAIV effectiveness and coverage.

## 2 Results

### 2.1 LAIV programme scenarios

A range of modelling scenarios representing different LAIV programmes were developed through consultation with government public health stakeholders (Figures 1). The scenarios targeted different age groups (school-based programmes, as well as programmes delivered to preschool-aged children) and assumed different levels of LAIV coverage and VE. LAIV scenarios for school-based programmes were defined as follows: Pessimistic (55% VE against hospitalisation and 40% coverage); Pessimistic-Central (65% VE and 40% coverage); Central (65% VE, 60% coverage); and Optimistic (80% VE and 80% coverage). Preschool-aged rollout was included in Pessimistic-Central and Central scenarios, with coverage for the target age groups in these scenarios assumed to be 40% and VE against hospitalisation set to 65%. Each coverage and VE scenario was applied to the following age-specific delivery scenarios: ages 5–*<*12 years (primary school rollout), ages 12–*<*18 years (secondary school rollout), and ages 2–*<*5 years (preschool-aged rollout), as well as in combinations of these age groups. A Baseline scenario was also defined, representing current IIV delivery only. In all LAIV scenarios, IIV programmes in the non-target age groups were assumed to be maintained and all influenza vaccines administered to children in target age groups were assumed to be LAIV. The LAIV scenarios were compared with the Baseline scenario (see below) to estimate the potential impact of LAIV on influenza infections, cases, hospitalisations, and deaths.

**Fig. 1.**
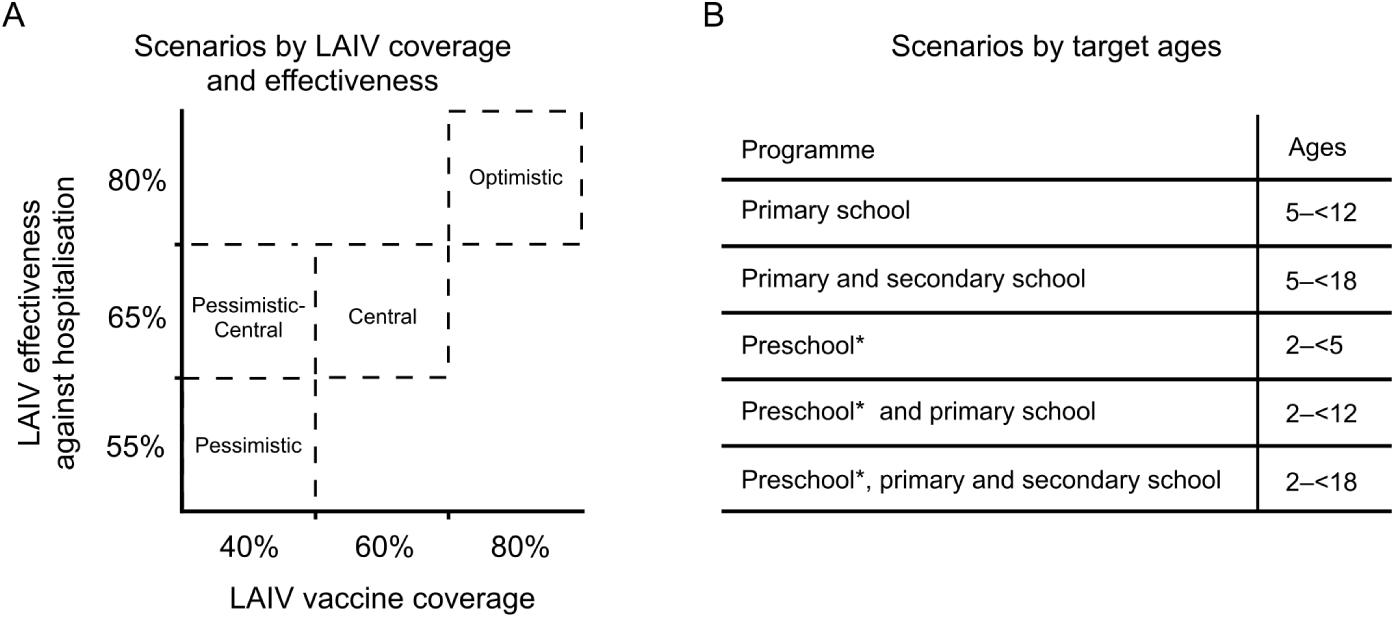
Illustration of LAIV programme modelling scenarios. Each modelling scenario assumed different levels of LAIV coverage and effectiveness and targeted different age groups. **(A)** The LAIV coverage and (mid-point) effectiveness (VE) against hospitalisation combinations for the Pessimistic, Pessimistic-Central, Central, and Optimistic LAIV scenarios for the school-aged programmes. Mid-point values and ranges of VE against other outcomes (infection, symptomatic disease, and death) are provided in Table 3. **(B)** Age groups targeted by different rollout scenarios. *^∗^*For preschool-aged programmes, we assumed 40% LAIV coverage in children aged 2–*<*5 years for both the Pessimistic-Central and Central scenarios and the Central VE value as per the illustration in panel A.

### 2.2 Estimating seasonal influenza epidemic dynamics in Australia: the Baseline scenario

Modelling teams first estimated the daily incidence of influenza infections, cases, hospitalisations, and deaths in the Australian population over a one-year horizon under a Baseline scenario (Figure 2). The Baseline scenario was intended to capture typical season influenza transmission dynamics in the Australian temperate seasonal context under the current national IIV programme (uptake by age group is provided in Table S5). Teams had access to the following Australian influenza surveillance datasets: daily influenza case counts stratified by age group and jurisdiction from 2015–2025; the weekly proportion of cases of influenza-like-illness who reported seeking healthcare/testing for influenza by age group from 2015–2025; and national age-specific influenza hospitalisations and deaths for 2023. Each team’s daily modelled case trajectories (Figure 2A) were consistent with the Australian case data used for calibration (Figure 2B). However, UoM produced a much larger range of epidemic timings and peak sizes compared to UNSW. This was due to differences in model structure, implementation, and statistical calibration approach (see Methods). A key difference between models was the range of annual infection attack rates (i.e. annual cumulative infections) at Baseline (Figure 2C). In the absence of Australian data to inform underlying infection dynamics (as opposed to case dynamics), teams took different approaches to modelling infections (and the proportion of infections that are detected and reported as cases). UoM allowed infection attack rates to range from 10–45% during model calibration (using Approximate Bayesian Computation), which translated to case ascertainment rates (CARs) of approximately 1–4%. In comparison, UNSW inferred baseline infection attack rates of approximately 12% (via Maximum Likelihood), assuming 81% of infections would be symptomatic and approximately 16% of symptomatic individuals would be tested, translating to a mean CAR of 12.3%.

**Fig. 2.**
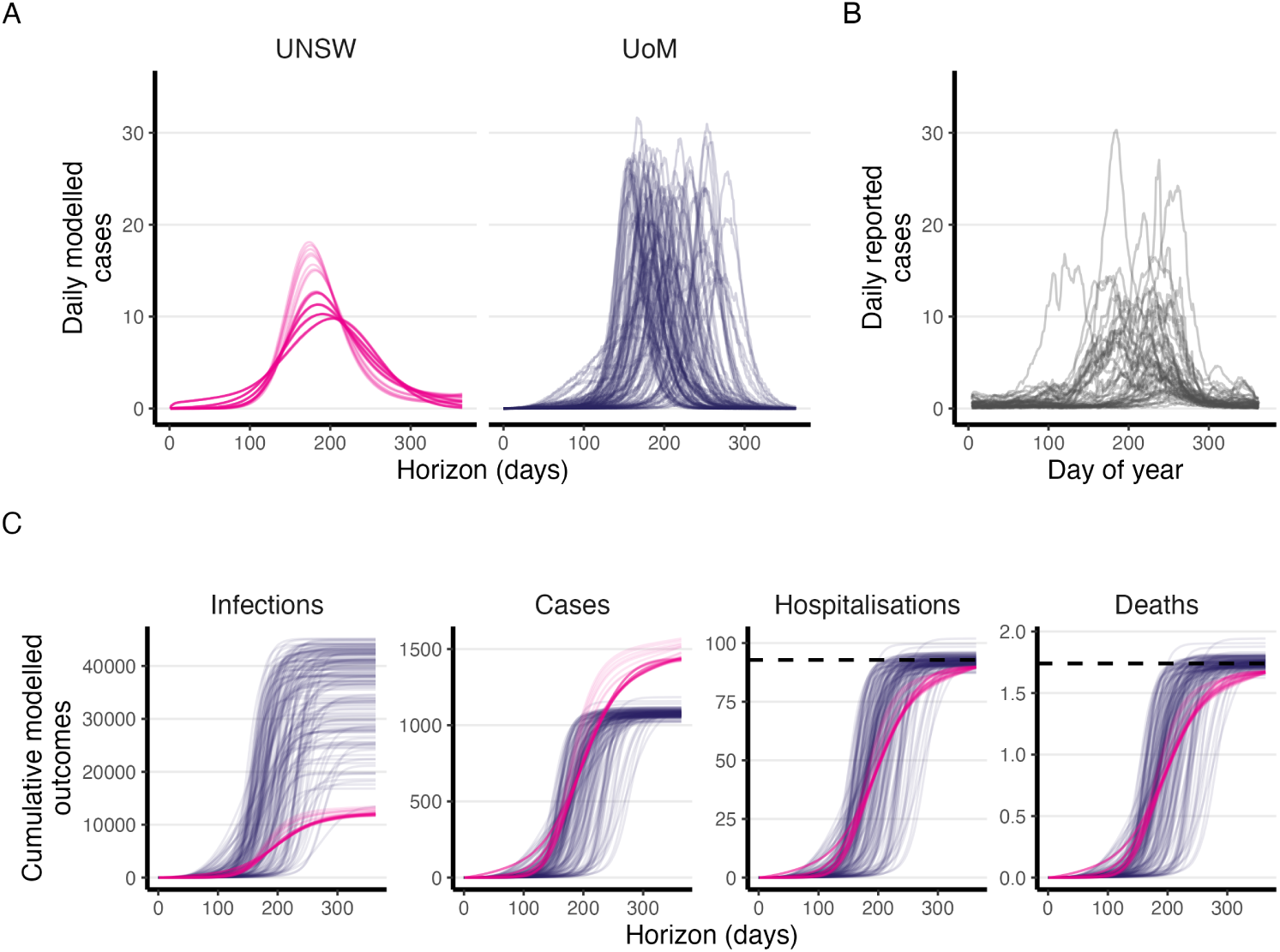
Modelled influenza outcomes under the Baseline scenario (no LAIV), and observed case counts in previous years. **(A)** Modelled daily cases of influenza per 100,000 population for UNSW (semi-transparent pink lines, left) and UoM (semi-transparent navy lines, right). The pink coloured lines represent model realisations from 40 fitted parameter sets, where each parameter set was fitted assuming a different initial level of population susceptibility (UNSW). Each navy coloured line (100 total) represents one model realisation from a randomly sampled model particle (of 518 accepted particles) (UoM). **(B)** Data on daily reported cases of influenza per 100,000 population. Each line represents a single combination of year (from 2015–2025, excluding 2020–2023) and Australian state/territory (all states/territories except the Northern Territory, which does not exhibit seasonality in influenza case patterns). Case data were sourced from the Australian National Notifiable Diseases Surveillance System (NNDSS). **(C)** Modelled cumulative outcomes of influenza per 100,000 population for UNSW (pink) and UoM (navy). Black dashed horizontal lines represent the total number of influenza hospitalisations and deaths in Australia in 2023, as reported by the Australian Institute of Health and Welfare and the Australian Bureau of Statistics respectively. Baseline hospitalisations and deaths for both teams were calibrated to these nationally aggregated data stratified by age. See Methods for further details on data sources and calibration approach.

Each team’s total cumulative modelled trajectories of hospitalisations and fatalities (Figure 2C) match with annual morbidity and mortality data for Australia (Figures S2 and S3). Both teams computed an infection hospitalisation ratio and infection fatality ratio for each cumulative modelled infection trajectory according to age-specific hospitalisation and mortality rates. Consequently total cumulative hospitalisations and deaths at Baseline are the same for all UNSW trajectories but vary for UoM trajectories due to the incorporation of stochastic variability.

### 2.3 Population-level impact of school-based LAIV programmes

Modelling teams estimated a substantial population-level benefit of LAIV implementation in school children compared to the Baseline scenario (Figure 3). An LAIV programme targeting primary school children only (ages 5–*<*12) was estimated to reduce annual influenza hospitalisations across all age groups by 9.4% (IQR: 2.5–14.6, UoM) and 13.1% (IQR: 12.2–13.3, UNSW) under the Central scenario of coverage (60%) and VE against hospitalisation (65%) (Table 1). Under the more Optimistic scenario (80% coverage, 80% VE), teams estimated a median annual reduction in population-level hospitalisations of 17.5% (UoM) to 22.6% (UNSW). Under the Pessimistic scenario (40% coverage, 55% VE), teams estimated a median reduction of 4.2% (UoM) to 6.6% (UNSW). With pessimistic coverage (40%) but central VE assumptions (65%) (the Pessimistic-Central scenario), teams estimated a median reduction of 5.9% (UoM) to 8.6% (UNSW) (Table 1).

**Fig. 3.**
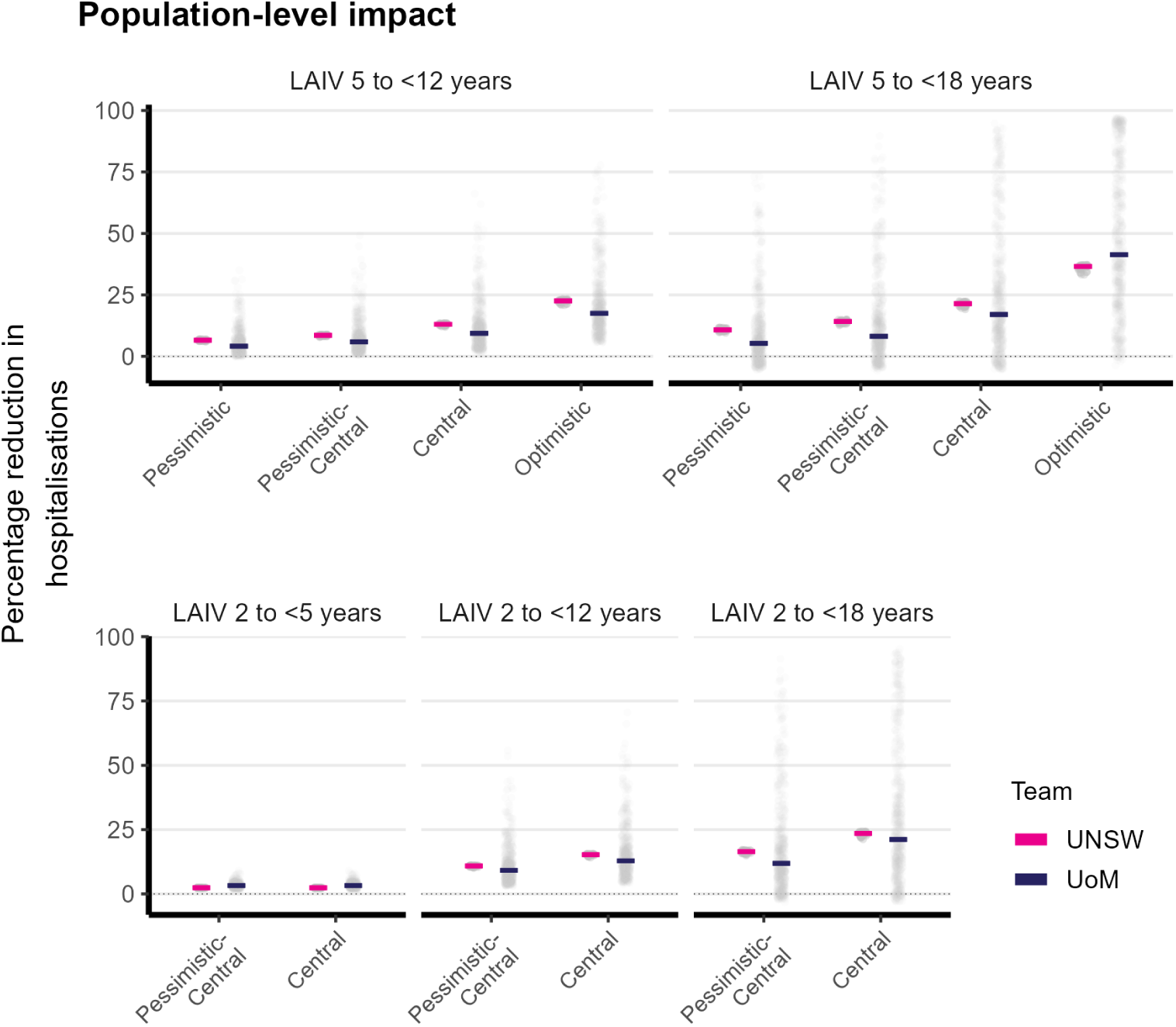
Modelled percentage reduction in population-level hospitalisations for the school-based LAIV scenarios (upper row), and the scenarios including preschool-aged children (lower row). Modelled impact is shown across the population, for four different effectiveness and coverage scenarios (Pessimistic, Pessimistic-Central, Central, and Optimistic), and for two modelling teams, UNSW (pink) and UoM (navy). For UNSW, grey dots represent the outcomes of 40 model realisations across parameter uncertainty. For UoM, each grey dot represents the median of outcomes from 50 stochastic model realisations of a single parameter vector (of 518). Coloured bars represent the median across grey dots. Results presented in terms of absolute impact per 100,000 population are shown in Figure S6.

**Table 1.** Estimated population-level impact of LAIV programmes. Percentage of annual events averted for each modelling team (UNSW and UoM), for each of cases, hospitalisations, and deaths, and for each LAIV programme and scenario. Point estimates represent the median averted events, and values in parentheses represent the interquartile range. Results presented in terms of absolute events averted are shown in Table S6.

|  | **UNSW** |  |  | **UoM** |  |  |
| **Scenario** | **Cases** | **Hospitalisations** | **Deaths** | **Cases** | **Hospitalisations** | **Deaths** |
|---|---|---|---|---|---|---|
| ***Pessimistic*** |  |  |  |  |  |  |
| LAIV 5–<12 | 6.9 (6.4, 7) | 6.6 (6.2, 6.8) | 4.2 (3.8, 4.5) | 6 (2.2, 8.9) | 4.2 (0.4, 7.2) | 1.3 (-2.8, 4.4) |
| LAIV 5–<18 | 12.7 (11.6, 13.1) | 10.8 (9.9, 11.2) | 8 (7, 8.3) | 8.5 (-0.7, 16.3) | 5.3 (-4.3, 13.7) | 1.3 (-9.5, 10.8) |
| ***Pessimistic-Central*** |  |  |  |  |  |  |
| LAIV 5–<12 | 8.9 (8.2, 9.1) | 8.6 (8, 8.8) | 5.6 (5, 5.9) | 8.1 (3.4, 11.3) | 5.9 (1.2, 9.2) | 2.2 (-3, 5.9) |
| LAIV 5–<18 | 16.6 (15.3, 16.9) | 14.2 (13.1, 14.6) | 10.6 (9.4, 11.1) | 12.1 (0.6, 22.2) | 8.2 (-4, 19.3) | 3.7 (-10.9, 16) |
| LAIV 2–<5 | 1.7 (0.4, 1.8) | 2.4 (2.3, 2.4) | 0.8 (0.6, 0.8) | 2.7 (1.7, 3.3) | 3.3 (2.1, 3.9) | 1.1 (0.1, 1.7) |
| LAIV 2–<12 | 10.6 (8.9, 10.7) | 10.9 (10.3, 11.0) | 6.4 (5.7, 6.7) | 10.8 (5.2, 14.5) | 9.2 (3.5, 13) | 3.5 (-2.5, 7.5) |
| LAIV 2–<18 | 18.2 (16.4, 18.5) | 16.5 (15.3, 16.8) | 11.4 (10.2, 12.0) | 15 (2.7, 25.5) | 11.9 (-1.5, 23.2) | 5.1 (-10.5, 18.5) |
| ***Central*** |  |  |  |  |  |  |
| LAIV 5–<12 | 13.6 (12.6, 13.9) | 13.1 (12.2, 13.3) | 8.5 (7.5, 8.9) | 12.9 (5.9, 17.6) | 9.4 (2.5, 14.6) | 4 (-3.5, 9.6) |
| LAIV 5–<18 | 24.9 (23.1, 25.3) | 21.4 (19.6, 21.9) | 16 (14.1, 16.7) | 22.9 (2.9, 41.6) | 17 (-4.1, 37.8) | 10.3 (-13.9, 33.2) |
| LAIV 2–<5 | 1.7 (0.4, 1.8) | 2.4 (2.3, 2.4) | 0.8 (0.6, 0.8) | 2.7 (1.7, 3.3) | 3.3 (2.1, 3.9) | 1.1 (0.1, 1.7) |
| LAIV 2–<12 | 15.2 (13.2, 15.4) | 15.3 (14.4, 15.5) | 9.3 (8.3, 9.7) | 15.7 (7.7, 20.7) | 12.8 (4.8, 18.2) | 5.3 (-3, 11.6) |
| LAIV 2–<18 | 26.4 (24.2, 26.8) | 23.5 (21.8, 23.9) | 16.8 (14.8, 17.5) | 26.5 (4.9, 44.6) | 21.2 (-1.4, 41.7) | 12.3 (-13.7, 36.6) |
| ***Optimistic*** |  |  |  |  |  |  |
| LAIV 5–<12 | 23.4 (21.5, 23.7) | 22.6 (20.9, 22.9) | 15.3 (13.4, 15.8) | 22.4 (12.1, 29.8) | 17.5 (6.6, 25.5) | 8.9 (-2.8, 18.3) |
| LAIV 5–<18 | 41.7 (38.6, 42) | 36.6 (33.3, 37) | 28.6 (24.9, 29.4) | 48 (12.4, 79.4) | 41.4 (1.1, 77.1) | 34 (-13.6, 74.4) |

If an LAIV programme were rolled out across both primary and secondary school settings, we estimated that the population-level benefit would approximately double (compared to primary only) in terms of reductions in hospitalisations, reducing hospitalisations by 17% (IQR: −4.1–37.8, UoM) to 21.4% (IQR: 19.6–21.9, UNSW) compared to Baseline under the Central scenario (Figure 3).

Estimated population-wide percentage reductions in infections and cases were similar to reductions in hospitalisations (Table 1, Figures S7–S8). Because we assumed that LAIV effectiveness against death was equal to that against hospitalisation, the estimated percentage impact of LAIV programmes on deaths and hospitalisations were the same (Figure S9). In absolute terms, teams estimated that a primary school-based LAIV programme (Central scenario) would result in median reductions in hospitalisations of 8.7 (IQR: 2.3–13.4, UoM) and 11.7 (IQR: 11–12, UNSW) per 100,000 people, with a median reduction in deaths of 0.7 (IQR: −0.6–1.7, UoM) and 1.4 (IQR: 1.3–1.5, UNSW) per one million people (Figure S6, Figure S9, Table S6). For a programme delivered to both primary and secondary school children, teams estimated an annual absolute reduction of 15.7 (IQR: −3.8–34.9, UoM) and 19.2 (IQR: 17.6–19.6, UNSW) in hospitalisations per 100,000 people, with reductions of 1.8 (IQR: −2.4–5.8, UoM) and 2.7 (IQR: 2.4–2.8, UNSW) in deaths per one million people (Table S6).

### 2.4 Age-specific impacts of school-based LAIV programmes

In all LAIV scenarios, we observed indirect effects; compared to the Baseline scenario, outcomes were prevented across all age groups, not only in those receiving LAIV (Figure 4, Figures S7–S10). The largest effects proportionally were in the age groups for which the intervention was targeted (capturing a combination of direct and indirect effects). For a programme targeting primary school children only and Central assumptions for coverage and VE, teams estimated a reduction in hospitalisations (and deaths) of 41.4% (IQR: 39.4–41.8, UNSW) and 45.3% (IQR: 32.9–51.4, UoM) in target age groups and 4.1% (IQR: −3.7–9.9, UoM) and 8.1% (IQR: 7.1–8.4, UNSW) in adults aged 65–*<*80 years. This effect translated to median absolute annual reductions in hospitalisations of 4.6 (IQR: −4.2–11.1, UoM) to 8.5 (IQR: 7.5–8.9, UNSW) per 100,000 adults aged 65–*<*80, and of 1.7 (IQR: −1.5–4.1, UoM) to 3.1 (IQR: 2.8–3.3, UNSW) deaths per million adults aged 65–*<*80 years (Table S7, Table S8).

**Fig. 4.**
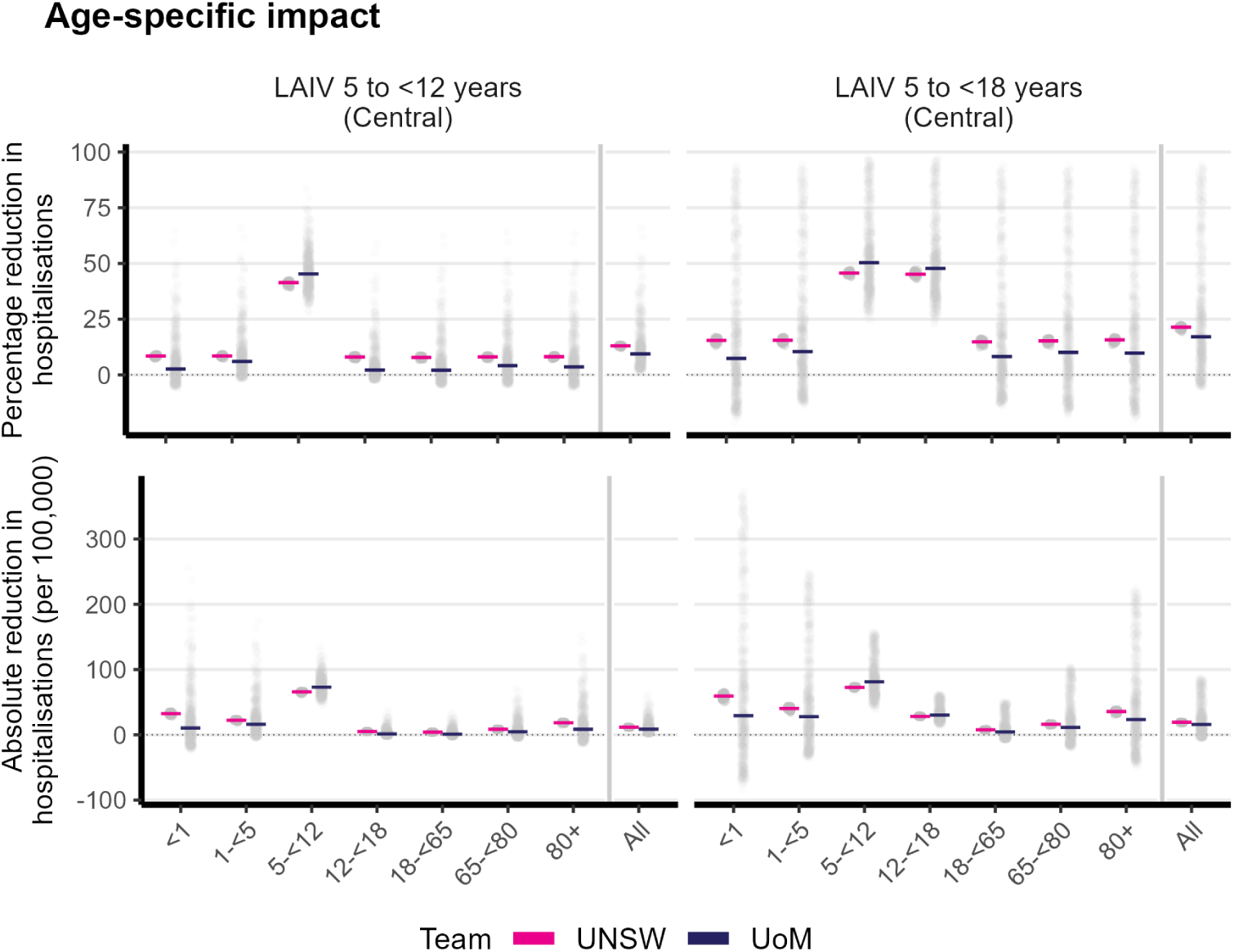
Estimated age-specific impact of the school-based LAIV programmes for the Central coverage and effectiveness scenario, in terms of reductions in hospitalisations. Impact is shown as both the percentage reduction in hospitalisations (upper row) and the absolute reduction in hospitalisations per 100,000 population (lower row), for both a primary school only programme (left hand panels) and a programme targeting both primary and secondary school children (right hand panels). The x-axis represents the modelled age groups in years. Results are shown for the two modelling teams, UNSW (pink) and UoM (navy). For UNSW, grey dots represent the outcomes of 40 model realisations across parameter uncertainty. For UoM, each grey dot represents the median of outcomes from 50 stochastic model realisations of a single parameter vector (of 518). Coloured bars represent the median across grey dots. Results for additional health outcomes and scenarios are shown in Figures S9–S10.

For a programme targeting both primary and secondary school children, the impact in older adults approximately doubled (Figures 4 and S9, Tables S7 and S8). Such a programme was estimated to reduce hospitalisations by 11.3 (IQR: −16.6–37.6, UoM) to 16.1 (IQR: 14.2–17, UNSW) per 100,000 adults aged 65–*<*80 years, and deaths by 4.2 (IQR: −6.1–13.9, UoM) to 6.0 (IQR: 5.2–6.3, UNSW) per million adults aged 65–*<*80 years (Tables S7 and S8). The modelled absolute age-specific averted cases and infections were less consistent between teams, with an estimated median annual absolute reduction in cases of 21.2 (IQR: −19–50.8, UoM) to 100.0 (IQR: 94.3–104.8, UNSW), and median reduction in infections of 506 (IQR: 483–529, UNSW) to 660 (IQR: −819–1400, UoM) per 100,000 adults aged 65–*<*80 years for the Central primary school programme (Tables S9 and S10).

### 2.5 Impact of a preschool-aged programme

For a programme targeting preschool-aged children only (assuming 40% coverage and 65% VE against hospitalisation), who make up just 3.4% of the total population, we estimated a small population-level reduction in influenza hospitalisations of 2.4% (IQR: 2.3–2.4, UNSW) to 3.3% (IQR: 2.1–3.9, UoM) (Figure 3 and Table 1). We found that the majority of the impact was concentrated within ages 2–*<*5 years with little indirect protection in older adults (Figure S10).

### 2.6 Cost-effectiveness of modelled LAIV programmes

All programmes, under the Central scenarios, except the preschool-aged-only programme as modelled by UNSW, were estimated to produce incremental cost-effectiveness ratios (ICERs) below the willingness-to-pay threshold of $50,000 per QALY gained, relative to the Baseline scenario (Table 2). This indicates that all programmes (except preschool-aged-only one as modelled by UNSW) would be cost-effective in an Australian setting. Specifically, the primary school programme (Central scenario) produced estimated mean ICERs (see Methods) of $9,097 (UNSW) and $11,804 (UoM) per QALY gained. For a combined primary and secondary school programme, estimated mean ICERs were $14,651 (UNSW) and $6,071 (UoM) per QALY gained. The largest component of QALYs gained across strategies was from averted non-hospitalised cases (43–52%), followed by averted deaths and hospitalisations.

**Table 2.** Cost-effectiveness of modelled LAIV programmes. Mean costs, quality-adjusted life-years (QALYs), and cost-effectiveness of LAIV programmes (based on epidemiological model outcomes under the Central scenarios) from the health system perspective in 2024 Australian dollars. Incremental cost-effectiveness ratios (ICERs) were calculated through pairwise comparison of each LAIV programme with Baseline, and incrementally to each other as a cost-effectiveness frontier with dominance and extended dominance principles applied and interpretation reported. Results are expressed per 100,000 population and presented separately for the UNSW and UoM teams. Results under $50,000 per QALY gain in the ICER frontier are considered cost-effective.

| **Programme** | **Cost** | **QALYs lost** | **Incremental Cost** | **Incremental QALY** | **ICER (baseline)** | **ICER (frontier)** | **Interpretation** |
|---|---|---|---|---|---|---|---|
| ***UNSW*** |  |  |  |  |  |  |  |
| Baseline | \$1,868,937 | 28.79 | - | - | - | **-** |  |
| LAIV 2–<5 | \$1,904,214 | 28.40 | \$35,277 | 0.40 | \$88,418 | - | Extendedly dominated by LAIV 5–<12 |
| LAIV 5–<12 | \$1,898,515 | 25.54 | \$29,578 | 3.25 | \$9,097 | \$9,097 | Cost-effective |
| LAIV 2–<12 | \$1,935,754 | 25.17 | \$66,817 | 3.62 | \$18,442 | - | Extendedly dominated by LAIV 2–<18 |
| LAIV 5–<18 | \$1,955,426 | 22.89 | \$86,489 | 5.90 | \$14,651 | \$21,460 | Cost-effective |
| LAIV 2–<18 | \$1,993,739 | 22.53 | \$124,802 | 6.26 | \$19,932 | \$107,003 | Not cost-effective |
| ***UoM*** |  |  |  |  |  |  |  |
| Baseline | \$1,878,896 | 25.97 | **-** | **-** | **-** | **-** |  |
| LAIV 2–<5 | \$1,903,074 | 25.39 | \$24,178 | 0.58 | \$41,574 | - | Extendedly dominated by LAIV 5–<12 |
| LAIV 5–<12 | \$1,912,251 | 23.15 | \$33,355 | 2.83 | \$11,804 | - | Extendedly dominated by LAIV 5–<18 |
| LAIV 2–<12 | \$1,937,373 | 22.56 | \$58,476 | 3.42 | \$17,122 | - | Extendedly dominated by LAIV 2–<18 |
| LAIV 5–<18 | \$1,917,752 | 19.57 | \$38,855 | 6.40 | \$6,071 | \$1,539 | Cost-effective |
| LAIV 2–<18 | \$1,940,271 | 18.88 | \$61,375 | 7.10 | \$8,646 | \$32,275 | Cost-effective |

When all programmes were compared incrementally in a cost-effectiveness frontier, the combined primary and secondary school programmes had an ICER of $1,539, which extendedly dominated the primary school-only programme when using UoM model outcomes. Here, extended dominance means that more QALYs would be gained at a lower ICER when both school-based programmes were implemented as compared to primary school-only. When using UNSW model outcomes, the primary school-only programme was cost-effective with ICERs of $9,097, and moving to a combined school-based programme yielded an ICER of $21,460. Furthermore, based on outcomes from the UNSW model, vaccinating all children aged between 2–*<*18 years also showed the greatest health gains, but was not cost-effective with an ICER of $107,003 per QALY gained. Based on outcomes from the UoM model, however, vaccinating all children aged between 2–*<*18 years produced the most QALYs gained of all programmes and was cost-effective at the $50,000 per QALY gained threshold with an ICER of $32,275. A one-way sensitivity analysis using the Central scenario demonstrated that the primary school programme and the combined primary and secondary programmes remained below the threshold of $50,000 per QALY gained for all economic parameter ranges considered, except for the upper LAIV vaccine price in the UNSW primary school-only and in the UoM combined primary and high school programme (Figure S11) (see Supplementary Methods). Four separate probabilistic sensitivity analyses were conducted incorporating: economic uncertainty only (i.e. using the mean of epidemiological model outcomes) (Figures S14 and S16A–B); economic uncertainty and epidemiological model outcomes within the IQR (Figures 5 and S16C–D); economic uncertainty and all epidemiological model outcomes (Figures S15 and S16E–F); and no economic uncertainty and all epidemiological model outcomes (Figure S16H–G). In the probabilistic sensitivity analysis based on the UNSW model outcomes within the IQR, four of the five Central scenarios showed greater than 90% probability of cost-effectiveness compared to the Baseline scenario at a willingness-to-pay threshold of $50,000/QALY gained (Figure 5A). In this analysis, LAIV delivered to 2–*<*5-year-olds was not likely to be cost-effective (Figure 5A). Based on UoM model outcomes within the IQR, all scenarios showed just over 50% probability of cost-effectiveness at that threshold (Figure 5B).

**Fig. 5.**
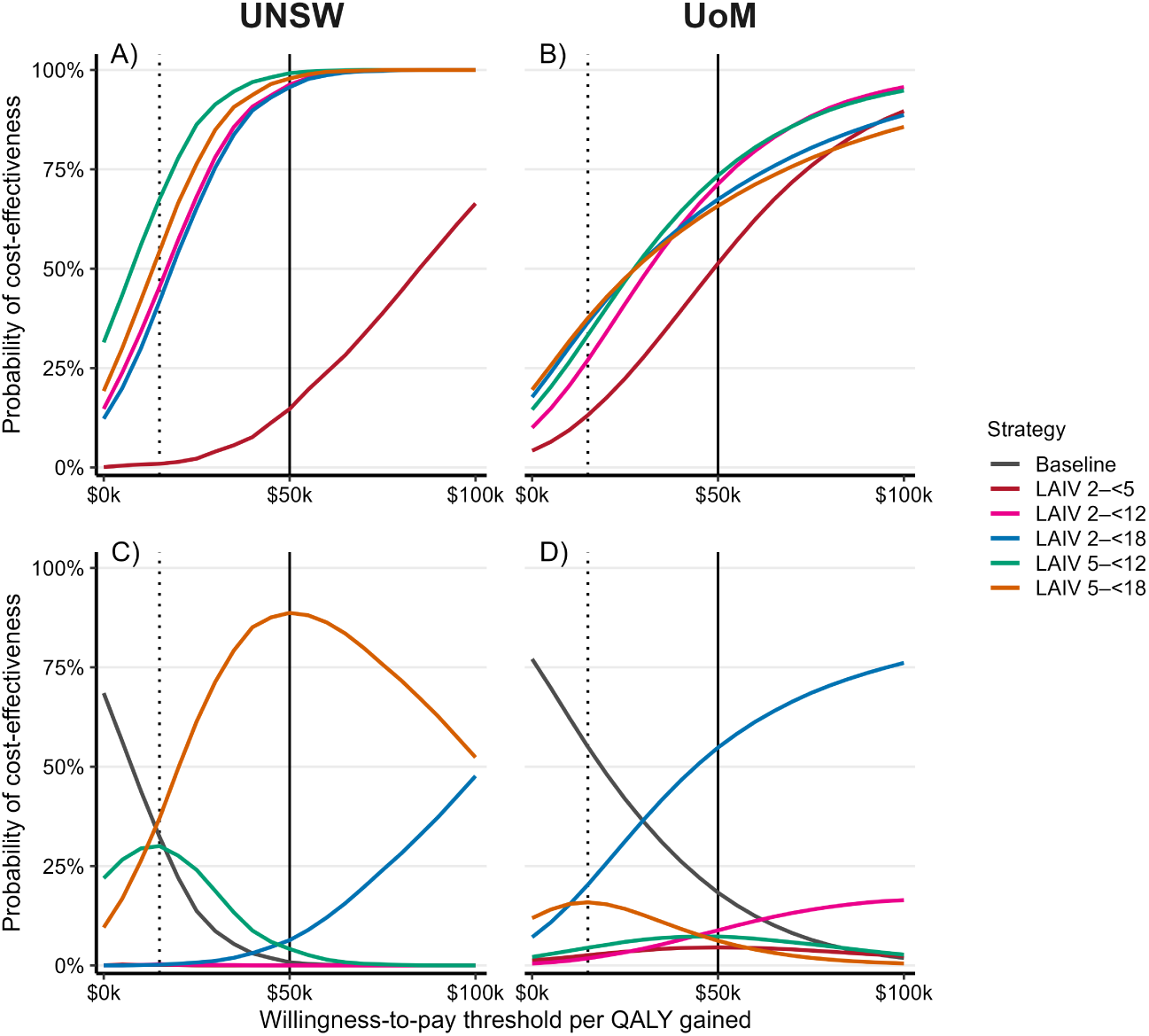
Cost-effectiveness acceptability curves using results from probabilistic sensitivity analyses of each Central scenario produced by the UNSW and UoM teams, based on total cumulative outcomes within the interquartile range of all epidemiological model realisations. LAIV programmes are compared pairwise to Baseline (panels A and B) and incrementally to each other (panels C and D). The vertical lines represents a willingness-to-pay of $50,000 per QALY gained (solid) and $15,000/QALY gained (dotted).

When comparing all programmes within the Central scenario incrementally along the cost-effectiveness frontier across all four probabilistic analyses, the LAIV 5–*<*18 programme based on the UNSW model, and vaccinating all children based on the UoM model, were the scenarios most likely to be cost-effective at a willingness-to-pay threshold of $50,000 per QALY gained (Figures 5C–D, S14C–D and S15C–D), with less certainty (i.e. reduced probability of being cost-effective) as uncertainty in epidemiological model outcomes was considered, especially for the UoM model (Figure S16).

Threshold analyses of the LAIV price indicated that this would need to remain under $47–$55 per dose to be cost-effective at the $50,000 threshold, depending on whether only primary school ($52, UNSW; $47, UoM) or both primary and secondary school programmes ($47, UNSW; $55, UoM) were implemented (Figure S13). Furthermore, the two-way sensitivity analyses (Figure S17) demonstrated that the ICER was far more sensitive to the cost of the LAIV vaccine than the cost of the IIV vaccine, indicating the cost of the LAIV vaccine is the more important factor.

## 3 Discussion

This study reports on the outcomes of a multi-model exercise conducted by the Australia–Aotearoa Scenario Modelling Hub to investigate the potential impact of LAIV programmes in regions of Australia that experience strong seasonality in influenza disease burden. We estimate that LAIV implementation in school children would have a substantial population-level benefit, including indirect effects in older adults. An LAIV programme in primary school children (ages 5–*<*12 years) with coverage of 60% (Central scenario) was estimated to reduce hospitalisations in target age groups by 40–45% (median estimates across the two modelling teams) and in non-target age groups by 4–8%. This indirect benefit in non-target age groups was estimated to approximately double with broader coverage (ages 5–*<*18 versus 5–*<*12) or higher uptake (80% versus 60%). Indirect effects of a primary school programme (Central scenario) translated to a substantial absolute reduction in hospitalisations of 8.7–11.7 annually per 100,000 people aged 65–*<*80 years, due to the high baseline risk of hospitalisation in this age group. These impacts resulted in favourable cost-effectiveness outcomes in comparison with the Baseline scenario for both primary and combined primary and secondary school vaccination strategies in the base case analysis.

We estimated a small impact if LAIV were delivered to preschool-aged children only (assuming 40% coverage); the majority of the impact was concentrated in the target age group, with minimal indirect protection in other age groups. This was due to the relatively small size of the 2–*<*5 years age group as a fraction of the general population, and less assumed mixing between preschool-aged children and other age groups, resulting in a smaller contribution to overall transmission compared to that from school-aged children. Because of the minimal impact on overall health outcomes, the preschool-aged only programme was not cost-effective based on the UNSW model outcomes, and had the largest ICER when compared to Baseline in the Central scenario based on the UoM model outcomes. For both models, the preschool-aged-only programme was extendedly dominated when compared to other LAIV programmes, indicating that other strategies would offer better value for money than preschool-aged only.

Teams estimated the impact of an LAIV programme on infections, cases, hospitalisations, and deaths. Our analysis, however, did not capture other important outcomes such as improvements in productivity due to reduced symptomatic respiratory illness or time spent caregiving [18, 19], which would likely contribute further to overall LAIV programme benefit and cost-effectiveness.

For LAIV delivery in school children, teams assumed a rollout in which the target coverage was achieved over six weeks in advance of the influenza season onset (i.e. when cases begin increasing). Such an early and rapid rollout may not be implementable in practice. If the rollout of LAIV were to overlap with the influenza season to a greater extent, due to either a slower rollout or later start to the programme, results would differ from those reported here. Specifically, because UNSW assumed that vaccine-induced protection does not wane over the influenza season, if vaccine rollout were slower, but target coverage was still attained before the onset of the influenza season, impacts estimated by UNSW would remain unchanged. If vaccine rollout were to overlap to a greater extent with the epidemic, UNSW’s estimated impact of the LAIV programme would be reduced. Conversely, due to the broad range of epidemic timings produced by the UoM model for the Baseline scenario, if LAIV were rolled out seven weeks later (i.e. approximately Australian school term 2 versus term 1), UoM’s estimated impact of the LAIV programme would be greater. This is because LAIV scenarios with a term 1 rollout shifted the timing of a fraction of UoM Baseline epidemics (approximately 20% of model particles) to occur later in the season — into a period when seasonal effects mean that transmissibility is higher, resulting in more infections (and other outcomes) in non-target groups than at Baseline [20]. This phenomenon produces negative percentage reductions in outcomes in non-target age groups, and sometimes at the population-level, for some UoM model particles. If LAIV scenarios assumed a term 2 rollout (i.e. overlapping with the influenza season), the timing of UoM Baseline epidemics for those model particles would not be shifted as late, producing fewer negative reductions in outcomes and increasing the median estimated impact of LAIV. These findings demonstrate that the timing of LAIV rollout is an important consideration, which warrants further model-based exploration than offered through our analysis. Nonetheless, the results presented here suggest that despite neither model including waning of vaccine-induced immunity, rolling out vaccination around the time when influenza cases begin increasing is likely more effective than rolling out in advance of the epidemic (acknowledging that epidemic timing is variable year-on-year and no reliable method exists for predicting it accurately [21]). The estimated impact in terms of median percentage reduction in health outcomes was consistent between modelling teams. Due to the greater variability of UoM outputs, results from all UNSW trajectories fell well within the range of UoM’s trajectories. For age-specific outputs, the UoM team estimated a slightly higher median impact of LAIV programmes in the targeted age groups, whereas UNSW estimated higher median impacts in the non-targeted age groups (in terms of both percentage and absolute reductions). When considering the median population-level estimates, UNSW’s effect sizes were slightly greater than UoM for all but the Optimistic scenario with LAIV rolled out to both primary and secondary school children, and the preschool-only scenarios (Pessimistic-Central and Central). These broadly translated to similar cost-effectiveness outputs between the two models (when considering the mean epidemiological model outputs only), with primary and combined primary and secondary programmes consistently being assessed as cost-effective. However, the larger mean effect size produced from the UoM model resulted in the combined school-based programmes extendedly dominating the primary school only programme, meaning greater economic efficiency would be achieved if the combined school-based programme were implemented. This interpretation differed in the UNSW model where both options were cost-effective with a higher ICER for the combined programme ($14,651) than the primary school only programme ($9,097). These findings highlight the uncertainty between the two models on which school-based programme would offer greater economic efficiency, driven by the difference in mean effect size between the two models.

While both teams in our study were able to access surveillance data on notified influenza cases, there was a lack of Australian data to guide assumptions about the level of underlying transmission and the fraction of infections that are reported as cases. Reported estimates of age-specific attack rates vary [22, 23], and teams consequently inferred different levels of influenza transmission at Baseline, with UoM simulating a much higher annual attack rate (with higher uncertainty) compared to that modelled by UNSW. However, a benefit of the multi-model exercise is the ability to capture a wide range of equally plausible epidemiological assumptions, and we found that these differences in modelled infections did not generally translate to large differences in median estimated percentage reductions in health outcomes between teams. Because of time lags in data publishing and aggregation of data by financial year prior to 2022, teams only had access to annual influenza hospitalisation data for a single calendar year (2023). In addition, considerable evidence suggests that influenza-coded morbidity data underestimates true influenza burden. It would be advantageous to investigate model outcomes under higher- and lower-severity seasons (in terms of clinical burden), and to account for potential under-ascertainment in influenza hospitalisation rates (which would have biased our estimates of cost-effectiveness downwards). Given the paucity of data on the anticipated costs associated with school-based LAIV delivery in the Australian context, we made a number of assumptions about LAIV programme costs. These results were shown to be robust in the one-way sensitivity analysis, with the cost of the vaccine itself having a much larger impact on the ICER in all scenarios. Additional data on the cost of the LAIV school-based programme would reduce some uncertainty in the cost-effectiveness estimates.

Few studies have used mathematical modelling approaches to explore the population-level impact of school-based LAIV strategies. In the UK, previous dynamic modelling and cost-effectiveness analyses informed the 2012 recommendation on school-based LAIV implementation [24]. A later extension of that analysis by Wenzel et al. estimated primary school-based LAIV programmes most likely to be cost-effective (over a range of scenarios explored) and preschool-aged programmes in 2–4-year-olds unlikely to be cost-effective, aligning with the conclusions of our analysis [25]. In terms of impacts on health outcomes, Wenzel et al. [25] estimated a percentage reduction in hospitalisations across all ages of approximately one third (13,791 average annual hospitalisations in the status quo scenario reduced to 8,871 annually for a UK primary school LAIV programme, assuming 55% coverage, 70% VE against infection in well-matched years, and 35% in poorly-matched years) [25]. While the modelled impact in Wenzel et al. was higher (compared to the median estimates of a 9–13% reduction in hospitalisations across teams in our study), both their model assumptions and calibration approach differed from our study, making reasons for the differences in modelled impact difficult to unpack. For example, Wenzel et al. made several different choices on how vaccination is modelled compared to our teams (e.g. they assumed an all-or-nothing vaccine, compared to a leaky vaccine as modelled by both teams in our study), and incorporated greater variability in VE by age group and season [25].

A more recent study by van Leeuwen et al. applied an age- and risk-stratified dynamic model to retrospectively estimate the impact of different elements of England’s influenza vaccination programme; modelled estimates from that study translate to approximately a 15–20% population-level reduction in hospitalisations due to school-based LAIV, broadly aligning with the magnitude of our estimates [26]. While surveillance data have generally suggested a positive population-level benefit of UK LAIV programmes [9, 27], the incremental rollout of the school-based programme in which additional age cohorts were included each year makes it challenging to fully quantify the effects of LAIV programmes, particularly disentangling the LAIV impact in non-targeted age groups from the direct benefits of the broader influenza immunisation programme [12].

We found several strengths in conducting a multi-model exercise compared to a single model analysis. Our study captured a greater range of potential outcomes of LAIV programmes in Australia than would have been reported by either of the single model outputs alone. A more faithful representation of uncertainty — by capturing variation due to different (and equally reasonable) modelling assumptions and approaches across multiple teams — is an established benefit of multi-model exercises, providing a stronger evidence-base for policy decisions [14–17]. For example, where findings from multiple models are similar despite different approaches, this can strengthen confidence in the robustness of those findings. In our study, despite the many differences between modelling approaches, both teams achieved consensus in terms of the median estimated magnitude of reductions in health outcomes and anticipated cost-effectiveness of LAIV programmes. Differences between models in multi-model exercises are also informative, for example by highlighting influential gaps in epidemiological knowledge or data. In our study, different assumptions across teams around annual infection attack rates underscored the lack of Australian data on infection dynamics (as discussed earlier). The quality and rigour of multi-modelling exercises are enhanced by the ease with which formal evaluation of model code, structure, assumptions, calibration, and outputs can be embedded in the process. Because of the prescribed combination of independent work and cross-group discussion that featured in our exercise (Figure 6), reasons for model consensus and difference were readily investigated, which sometimes prompted changes in modelling approach. Both teams took opportunities to refine their analysis and submit updated outputs following the cross-group discussions and internal peer-review processes, enhancing the quality of each team’s outputs, and ultimately the synthesis report provided to policy stakeholders. Key public health policy stakeholders were consulted, by design, throughout the exercise; this engagement informed the scenario design, identification of the most appropriate surveillance data for model calibration, and ensured the relevance of results for future policy deliberations. Findings were presented to Australia’s peak policy committee for communicable diseases (the Communicable Diseases Network of Australia), the National Respiratory Infections Surveillance Committee, and the Australian Technical Advisory Group on Immunisation.

**Fig. 6.**
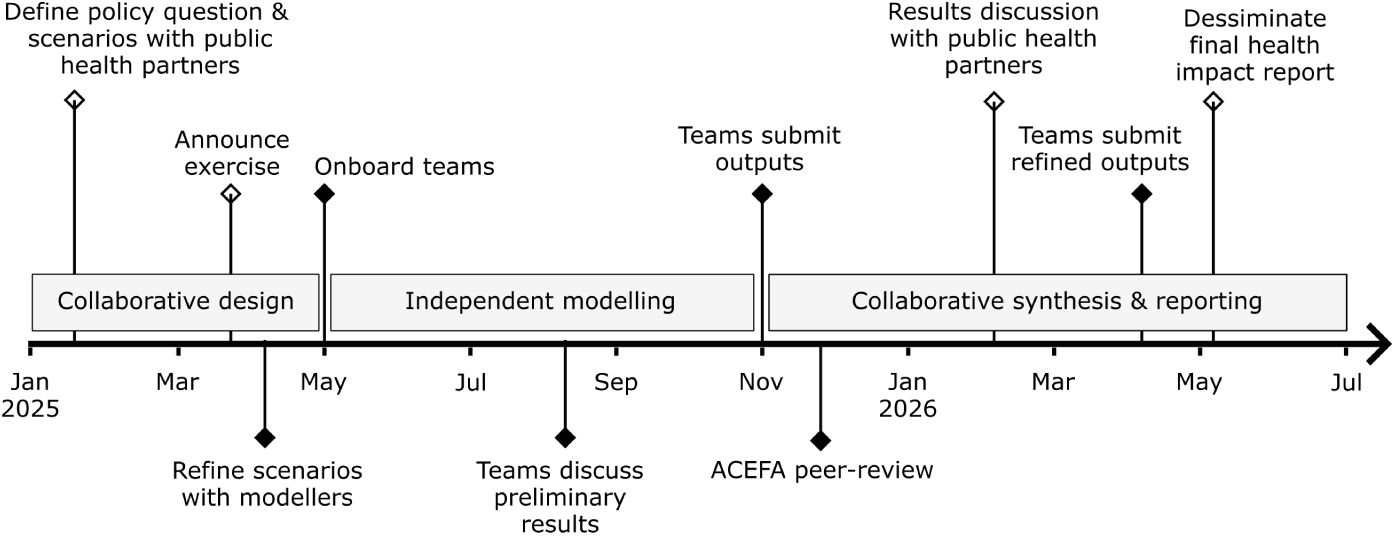
Illustration of the timeline for the multi-model exercise, from February 2025 to mid-2026. The process can be represented by three broad phases: collaborative design, independent modelling, and collaborative synthesis and reporting (the latter of which also captures the cost-effectiveness analysis). In the diagram, hollow diamonds represent processes that involved engagement with external policy partners, and filled diamonds represent internal processes (within the Australia–Aotearoa Scenario Modelling Hub and the modelling teams).

## 4 Methods

### 4.1 Overview of the multi-modelling exercise

In early 2025, the Australia–Aotearoa Scenario Modelling Hub, which is coordinated by the Australia–Aotearoa Consortium for Epidemic Forecasting and Analytics (ACEFA), held a “scenario design” consultation session with jurisdiction-level and national government officials from Australia and Aotearoa New Zealand with expertise in communicable disease epidemiology and surveillance, vaccination programme implementation, and public health policy. Attendees also included members of the Communicable Diseases Network of Australia and the Australian Technical Advisory Group on Immunisation. The session was used to define the modelling question and develop policy scenarios.

Teams were required to model influenza transmission over a one-year horizon in a population of one million with an age structure corresponding to that of Australia and for a temperate seasonal transmission setting (i.e. producing a strong annual winter influenza epidemic). Modelling teams were provided with public health surveillance data to use in model calibration (Section 4.4). While teams implemented specified modelling scenarios relating to vaccine effectiveness, coverage, and timing (Section 4.2), decisions around model structure, epidemiological assumptions, and calibration were otherwise made independently. Throughout 2025, modelling teams worked independently on model development and calibration, meeting twice during this period to discuss areas of alignment and differences in preliminary results, and to agree on any updates to the scenario specifications. Following team submission of outputs, the methodology and findings of each team were peer-reviewed by three ACEFA members from different institutions to the participating research teams and who had not yet been involved in the modelling analyses (Figure 6).

Towards the end of 2025, estimated health impact outputs from the models were synthesised, with assumptions refined based on public health partner feedback. A combined report on modelled health impact was disseminated to public health policy stakeholders in early 2026, after which a cost-effectiveness analysis was then performed using the final model outputs. A summary of features of each team’s model is provided in Table S11, with full model descriptions available in [20] and [28].

### 4.2 Scenarios modelled

Each modelling team simulated the following vaccination rollout scenarios:

- Current inactivated influenza vaccine (IIV) only (Baseline)
- LAIV in 5–*<*12-year-old children (primary school rollout)
- LAIV in 5–*<*18-year-old children (primary and secondary school rollout)
- LAIV in 2–*<*5-year-old children (preschool-aged), with additional scenarios that captured the impact of a 2–*<*5-year-old programme alongside school-based programmes (2–*<*12-year-old rollout, and 2–*<*18-year-old rollout).

Outcomes (infections, cases, hospitalisations, and deaths) were projected over a one-year time horizon (January–December) with a single LAIV campaign in children implemented in advance of the winter (June–August) in that year. IIV programmes in other age groups were maintained across all scenarios. The LAIV scenarios were compared with the Baseline scenario to estimate the potential impact of LAIV.

### 4.3 Scenario specifications

Teams aligned on the assumptions made for IIV and LAIV coverage (Table S5) and effectiveness (Table 3), with combinations of coverage and effectiveness values used to specify the Pessimistic, Pessimistic-Central, Central, and Optimistic scenarios (Figure 1).

**Table 3.** Vaccine effectiveness (VE) against different influenza outcomes by scenario.

| **Outcome** | **IIV<br>All scenarios** | **LAIV<br>Pessimistic** | **LAIV<br>Pessimistic-Central** | **LAIV<br>Central** | **LAIV<br>Optimistic** |
|---|---|---|---|---|---|
| Infection | 44%<br>(38–50%) | 44%<br>(38–50%) | 56%<br>(44–69%) | 56%<br>(44–69%) | 75%<br>(63–88%) |
| Symptomatic disease | 55%<br>(50–60%) | 55%<br>(50–60%) | 65%<br>(55–75%) | 65%<br>(55–75%) | 80%<br>(70–90%) |
| Hospitalisation | Same as for symptomatic disease |  |  |  |  |
| Death | Same as for symptomatic disease |  |  |  |  |

For the Baseline scenario with IIV only, coverage was based on data from the National Centre for Immunisation Research and Surveillance (NCIRS). Teams assumed coverage of 15% in infants and children up to age 5 years, 10% in children aged 5–17 years, 20% in working-age adults aged 18–64 years, and 55% in adults aged 65 years and older [29]. For the LAIV scenarios in primary school and secondary schools, Pessimistic, Central, and Optimistic coverage levels were 40%, 60%, and 80% respectively, informed by discussion with policy stakeholders. For the scenarios with LAIV delivery in preschool-aged children, the Central coverage was 40%. Teams assumed that individuals were vaccinated at most once, i.e. those who receive the IIV were not eligible for the LAIV and vice versa. In the LAIV scenarios, both teams assumed that any age group targeted for LAIV received that vaccine product instead of IIV (i.e. only one product type was rolled out within any single age group). Coverage assumptions are summarised in Table S5.

The published literature on IIV and LAIV vaccine efficacy and effectiveness was reviewed to inform the effectiveness assumptions for each product. Evidence was first collated on vaccine efficacy/effectiveness against developing symptomatic disease. For the Central estimate of IIV effectiveness, teams used an estimate of 55% reported in the Annual Australian Respiratory Surveillance Report 2024 [4]. Evidence on the efficacy and effectiveness of LAIV versus IIV is mixed, which is likely due to vaccine alignment with the circulating influenza strain in the years surveyed, the population, and disease outcomes against which efficacy/effectiveness was reported. Early studies indicated that LAIV was more efficacious compared to IIV [30], and recent studies suggest comparable efficacy/effectiveness between the two vaccine types [31–33]. Therefore, for the pessimistic scenario, teams assumed LAIV effectiveness was equal to that of IIV. A UK study estimated effectiveness of LAIV against sentinel primary-care attendance (where influenza infection was laboratory confirmed) in 2–17-year-old children of 68% (95% CI 55–78%), and a systematic review and meta-analysis estimated efficacy of 83% (95% CI 69–91%) for LAIV in children aged 6 months to 7 years [34, 35]. An updated Cochrane review published in 2018 estimated a pooled efficacy against symptomatic influenza of 72% (95% CI 45–86%), but most studies included in that review were conducted in younger children [36]. Given these efficacies reported in the available published evidence, Central effectiveness against symptomatic disease was set to 65% (range 55–75%). For the Optimistic scenario, effectiveness was set to 80% (range 70–90%) (Table 3).

Teams assumed that protection against disease is likely to be higher than protection against infection, and therefore calculated effectiveness against infection from the estimated effectiveness against symptomatic disease, by assuming that the vaccine reduced the risk of symptomatic disease conditional on infection by 20% [37]. Finally, teams assumed the same effectiveness against symptomatic disease, hospitalisation and death (Table 3) [38].

Vaccine rollout assumptions were aligned across both modelling teams, with campaigns assumed to start on 1 March (Figure S1). For IIV, rollout timing was based on national weekly influenza vaccination coverage data by broad age group (6mo–*<*5, 5–*<*15, 15–*<*50, 50–*<*65, and *≥*65) [29]. The IIV campaign was assumed to take place over 24 weeks and was implemented according to the mean vaccination rate from 2021 to 2024. The vaccination rate varied by week and was determined by the overall vaccination coverage of the age group (Table S5) and the overall speed of delivery of that vaccine (Table S1). IIV delivery speed was estimated in several steps using cumulative influenza vaccination coverage data from NCIRS [29]. First, data were aggregated across age groups. Second, the number of weekly doses was divided by the cumulative total of that year, providing the weekly IIV delivery rate. The LAIV 5–*<*12 and 12–*<*18 campaigns were rolled out over six weeks and vaccines were administered at a constant rate. The LAIV 2–*<*5 campaign occurred over 12 weeks and vaccines were administered at twice the rate of IIV delivery (Figure S1). National weekly influenza vaccination coverage data by age group for 2021–2024 was sourced from the National Centre for Immunisation Research and Surveillance (NCIRS) [29].

### 4.4 Datasets provided to teams

A range of Australian influenza surveillance datasets were provided to teams for model calibration. State-level daily influenza case counts stratified by age group and jurisdiction from 2015–2025 were provided by the National Notifiable Diseases Surveillance System (NNDSS). FluTracking [39], a participatory surveillance system, provided data on the weekly proportion of respondents reporting influenza-like-illness (specifically a new episode of fever and cough) and seeking healthcare/testing for influenza due to influenza-like-illness stratified by age from 2015–2025. National age-specific influenza hospitalisations per 100,000 population for 2023 were computed using data from the Australian Institute for Health and Welfare (AIHW) and Australian Bureau of Statistics (ABS). Specifically, total hospitalisations by age group were extracted from the July–December and January–June data within the 2022–2023 and 2023–2024 AIHW Principal diagnosis data cubes respectively (filtered to codes J09, J10, J10.1, and J10.8), and linked to ABS population data for 2023 to calculate age-specific influenza hospitalisation rates (Figure S2). National age-specific influenza deaths per 100,000 population for 2023 were computed using mortality and population data from the ABS [40]. These data were used to estimate age-specific influenza deaths for age groups from 0–19 years up to 90+ years, and 10-year age groups within. For age-specific rates of influenza death per 100,000 within the 0–19-year-old age group, we applied the age-specific distribution of influenza deaths in children reported in McRae et al. 2025 to the overall 0–19 years ABS-derived rate [41] (Figure S3). Teams each sourced additional epidemiological data as required to inform or calibrate their own model.

### 4.5 Model descriptions

A comparison of key model features, implementation, and calibration approaches across the UoM and UNSW modelling teams is provided in Table S11.

#### 4.5.1 University of Melbourne team

The UoM team developed a stochastic compartmental model of seasonal influenza transmission, stratified by infection status (susceptible, infectious, recovered), age, vaccine status, and immunity status (Figure S4) [20]. Prior immunity (either infection-induced or vaccine-induced in a previous season) was assumed to wane over time, with a range of half-lives considered (250 days–5 years). Seasonality was incorporated via time-varying transmission rate using a sinusoidal function. A combination of Latin Hypercube Sampling and Approximate Bayesian Computation (ABC) was employed to identify model parameters consistent with seasonal influenza transmission dynamics in the Australian context. Simulations were performed for each LAIV scenario using the influenza transmission model and estimated parameters from the ABC step.

For the ABC step, simulation outputs were compared to three observed epidemic targets: the population level infection attack rate (10–45%), epidemic peak timing (day 147–289 [January 1 is day 1]), and IIV effectiveness against infection (38–50%). All targets were specified as a range within which a simulation’s output needed to fall in order for that simulation (and hence its parameters) to be accepted.

The Baseline scenario outcome (total infections by age group) of each (accepted) parameter vector was linked to age-specific case and hospitalisation rates (per 100,000 population). This enabled a case ascertainment rate (CAR), infection hospitalisation rate (IHR), and infection fatality rate (IFR) (by age group) to be identified for each parameter vector. The CARs, IHRs, and IFRs were then used to calculate the case, hospitalisation, and death outcome, respectively, from each scenario’s infection outcome. Results are presented as the median of 50 stochastic simulations from each of the 518 parameter vectors.

#### 4.5.2 UNSW Sydney team

The UNSW team developed an age-structured deterministic compartmental model of seasonal influenza transmission [28]. The simulated population was stratified by age and immunity status: unvaccinated without prior immunity, unvaccinated with prior immunity, and vaccinated. Within each age and immunity stratification, the population was further classified by disease state (susceptible, exposed, infectious, and recovered) (Figure S5). Seasonality in transmission was captured using a sinusoidal forcing function. A fixed population size was assumed with no ageing (and therefore no births and deaths), with the relative size of age groups informed by Australian demographic data, and assortative contact mixing informed by UK data from the POLYMOD study [42]. No waning of either infection- or vaccine-induced immunity was assumed over the modelled (one-year) time horizon.

For the “unvaccinated with prior immunity” compartments, prior immunity was assumed to confer partial protection against acquiring infection, and this reduction in susceptibility was assumed to increase linearly over the first 18 years of life (from 0% at birth, to 21% at age 18, and uniform thereafter).

NNDSS data on notified age-specific influenza cases for all Australian states and territories were used to calibrate the model. Because notifications represent only a proportion of infections, age-specific fractions of infections that seek medical care were estimated using data from FluTracking, with the overall probability of test-seeking assumed to increase linearly betweeen 2015 and 2019 (and remain fixed from 2022 onwards). A fixed 81% of all infections were assumed to be symptomatic [43]. The transmission model was fitted using maximum likelihood estimation to the weekly age-specific case notification data, aggregated across all states and territories, for years 2015–2025 (excluding 2020 and 2021). While the model was fitted to data for all years simultaneously, the fitted parameter set corresponding to the year 2023 was then used for the analysis. The calibration process was repeated for 40 sets of parameters capturing a range of initial levels of infection prevalence and prior immunity, with these 40 fitted parameters sets implemented for all scenario simulations.

### 4.6 Cost-effectiveness analysis

Details of cost inputs for vaccine dose, programme, and treatment used for the cost-effectiveness model are in Table S1, with a full description of methods in the Supplementary Material. Briefly (in 2024 Australian dollars), vaccine dose costs for LAIV were estimated at $25.00 and IIV estimated at $10.00 using a range of Australian and international price sources. Two delivery cost estimates were considered, depending on whether age groups were receiving the vaccine through a school-based ($12.77) or non-school-based programme ($26.01). In line with Australian government policy, a government information payment of $6 was also considered for children in the preschool-aged categories [44].

Baseline population utilities were obtained from age-specific population norms, measured from the EQ-5D-5L using Australian tariffs [45]. Consistent with other influenza-related Australian Pharmaceutical Benefits Advisory Committee (PBAC) submissions [46], QALY losses were obtained from a prior study on influenza HR-QoL, separated by hospitalised and non-hospitalised cases in Spain [47]. Future QALY losses from influenza deaths were calculated by applying the Australian quality-of-life norms by age to estimated life expectancy based on Australian life tables [45, 48]. Future QALYs gained though averted mortality were discounted to present time value using a 5% discount rate as recommended in the PBAC guidelines [49]. Other health and cost outcomes occurred within a single year and thus were not discounted.

The cost-effectiveness model used outputs from the two infectious disease models to estimate costs and QALYs from the healthcare system perspective for each programme. Utility decrements, cost of illness, and intervention costs were applied by age group and programme, aligning to parameters in Tables S1, S2, and S4. Primary cost-effectiveness results were estimated using the full set of simulation outputs from each transmission model to retain epidemiological uncertainty in projected infections, cases, hospitalisations and deaths. Specifically, for each set of epidemiological model outputs, we computed costs and QALYs for each model realisation (*n* = 40 for UNSW and *n* = 518 for UoM). We then computed the mean difference in costs and QALYs across all pairs of scenario and Baseline realisations, and took the ratio of these mean differences to produce ICERs reported in Table 2. Cost-effectiveness results of each vaccination programme are presented as incremental cost-effectiveness ratios (ICERs) compared to the Baseline scenario of no LAIV and as a cost-effectiveness frontier compared incrementally across strategies where relevant. The ICERs were compared to a willingness-to-pay threshold of $50,000/QALY gained, a commonly used threshold in the absence of a strict decision making threshold in Australia [50]. Some evidence suggests a much lower threshold for vaccines in Australia [51], therefore a lower threshold of $15,000/QALY gained was also considered for all figures to guide interpretation, with the higher threshold used as the primary threshold for analysis.

Deterministic one-way sensitivity analyses of economic parameters (Tables S1 and S4) were conducted. Cost-effectiveness planes (Figure S16 and acceptability curves (Figures 5, S14 and S15) were generated from four probabilistic sensitivity analyses incorporating different levels of economic and epidemiological uncertainty. Analyses one to three (Figure S16A–F) incorporated economic parameter uncertainty (where random draws were taken from probability distributions for each economic parameter) and different levels of epidemiological uncertainty, while analysis four (Figure S16G and H) incorporated full epidemiological uncertainty but no economic uncertainty (i.e. base case economic parameter values). Analysis one included only the mean of total cumulative outcomes across all model realisations from each epidemiological model, analysis two included total cumulative outcomes within the interquartile range (IQR) of all model realisations, and analysis three included total cumulative outcomes of all epidemiological model realisations. While analysis two was chosen as the primary probabilistic sensitivity analysis, all four are presented to illustrate the contribution of epidemiological and economic uncertainty to the cost-effectiveness outputs. A two-way sensitivity analysis of both types of vaccine costs was conducted and stratified by threshold ranges which may be useful for decision makers in the absence of a predetermined willingness-to-pay threshold. Threshold analyses on the LAIV vaccine price were used to determine the maximum cost-effective LAIV price across a range of willingness-to-pay thresholds.

## Data Availability

Influenza hospitalisation data from the Australian Institute of Health and Welfare, and Australian population and influenza deaths data from the Australian Bureau of Statistics, used to estimate hospitalisation and death rates, are available in the GitHub repository. Note that the data used to estimate influenza cases were obtained from Australian National Notifiable Disease Surveillance System (NNDSS) and from FluTracking. NNDSS and FluTracking data are not able to be shared under the terms of our data access agreements.

https://github.com/abhogan/acefa-joint-2026

## Supplementary information

Please refer to the Supplementary material.

## Acknowledgements

We thank the public health stakeholders who contributed to the scenario design and feedback consultation sessions. National Notifiable Disease Surveillance System data were provided by the Interim Australian Centre for Disease Control, Australian Government Department of Health and Aged Care, on behalf of the Communicable Diseases Network Australia (CDNA). We thank public health staff and data managers in state and territory health departments, and the Australian Government Department of Health and Aged Care, along with state and territory public health laboratories. We also acknowledge the public health officers, medical officers, epidemiologists, and systems specialists who contributed to the collection and curation of datasets provided by FluCAN and FluTracking, as well as community participants of the FluTracking system.

This research was supported by use of the Nectar Research Cloud, a collaborative Australian research platform supported by the NCRIS-funded Australian Research Data Commons (ARDC), and by the University of Melbourne Research Computing Services.

## Declarations

- Funding. ACEFA is an Australian NHMRC Centre for Research Excellence (2035303). MJP was supported by the Marsden Fund (grant number 24-UOC-020). BL, AD, FMS and ABH are supported by NHRMC Investigator Grants (APP2034686, APP2025362, APP2010051, APP2009278). OE is supported by a University of Melbourne McKenzie fellowship. ACC was funded by an NHMRC Investigator Grant. JMM was supported by an ARC Laureate Fellowship (FL240100126).
- Conflict of interest. JMM, AC and KM are members of the Communicable Diseases Network Australia. KM and JGW are members of the Australian Technical Advisory Group for Immunisation. All other authors have no conflicts to declare.
- Ethics approval. This study received research ethics approval from the University of Melbourne Human Research Ethics Committee (application identifier 2024-26949-50575-3).
- Consent for publication. Not applicable.
- Data availability. Influenza hospitalisation data from the Australian Institute of Health and Welfare, and Australian population and influenza deaths data from the Australian Bureau of Statistics, used to estimate hospitalisation and death rates, are available in the GitHub repository (see Code availability). Note that the data used to estimate influenza cases were obtained from Australian National Notifiable Disease Surveillance System (NNDSS) and from FluTracking. NNDSS and FluTracking data are not able to be shared under the terms of our data access agreements.
- Code availability. The code used to produce the analyses in this manuscript is available in the GitHub repository: https://github.com/abhogan/acefa-joint-2026. Code used to implement each of the two models are available at https://github.com/TiffanyNL/unsw_influenza (UNSW Sydney) and https://github.com/DrBoxie/ACEFA_scenario_modelling (University of Melbourne).
- Contributions. Study conception and leadership: FMS and ABH; Model development and analysis: TL, EB, IJS, PA, ARY, and OE; Data processing: ARY, KLS, RT; Interpretation of results: all; Supervision: FMS, ABH, AD, JMM, JGW, OE; Prepared first draft of manuscript: FMS and ABH; Manuscript reviewing and editing: all; All authors approved the submitted version.

## Extended data

### A Supplementary methods

#### A.1 Economic analysis

##### A.1.1 Cost inputs

Costs for vaccines (LAIV and IIV) as well as programme costs associated with delivering these vaccines to each age group were considered. These were school-based (for both primary and secondary school students receiving LAIV) or health system-based (for all other ages and the IIV programme). The cost inputs used in the model are presented in Table S1, with a breakdown of the cost by age group and vaccination programme presented in Table S2. All costs unless otherwise specified are presented in 2024 Australian dollars (AUD).

###### Vaccine unit costs

The vaccine price of LAIV is not currently available for Australia. As price negotiations in Australia are private arrangements post negotiation between PBAC and the sponsor, the confidential net price of the vaccine remains an unknown. Vaccines not included in Australia’s National Immunisation Program (NIP) are also often unknown, and pharmaceutical companies use this information for price negotiations [63]. Accordingly, the lower bound for the analysis was from existing LAIV prices from the UK from 2016 [25, 55], which were inflated using World Bank gross domestic product deflators for the British pound [64] and converted to AUD using the 2024 World Bank exchange rate [65], resulting in a vaccine price of $21.83. The upper bound was selected as the market price currently supplied from pharmacies in Australia of $49.99 [54], although this estimate likely also includes delivery costs rather than the cost for the vaccine alone. A price that is 50% of the market price was selected as the base case of the analysis ($25.00).

IIV is currently government funded for: Aboriginal and Torres Strait Islander peoples aged 6 months and over, children aged 6 months to under 5 years, pregnant women, people aged 65+ and people who have medical conditions that mean they have a higher risk of getting serious disease. For the upper estimate we have used the recommended market price for egg-based IIV of $34.95 [53]. The base case estimate, was selected as 50% of the online retail price of $19.99 [52]. The lower bound estimate was estimated at 50% of the base case estimate.

###### School-based LAIV programme costs

Little is known of the school-based delivery costs of an LAIV campaign, though the currently available evidence suggests that intranasal delivery could be performed by vaccine nurses at a faster rate than for intramuscular delivery [66]. Only one costing study from the UK has estimated delivery costs for this type of vaccine programme, estimating these to be equivalent to $3.95 when accounting for travel, vaccine administration, and wastage costs [25]. This estimate was used as the lower bound of the analysis. Given the uncertainty of applicability to an Australian context, the higher bound in our analysis came from an estimate for a school-based HPV vaccination programme in Australia [56]. The programme costs were halved from $35.28 to $17.64 to reflect that the HPV study used a two-dose vaccine schedule while LAIV is single-dose, and adjusted for inflation for a cost of $21.58. The mean of those two estimates ($12.77) was used as the base case for the analysis.

**Table S1.** Health economic model inputs for vaccine, programme, and health costs. All costs are expressed in 2024 Australian dollars. Gamma distributions were used to parametrise all cost distributions in the model.

| **Cost parameter** | **Value** | **Range** | **Source/Details** |
|---|---|---|---|
| **Vaccine cost** |  |  |  |
| IIV | 10.00 | 5.00–35.00 | Base estimate is equivalent to 50% of vaccine retail price [52]. Upper value is CSL recommended retail price [53]. Lower estimate is 50% of the base case estimate. |
| LAIV | 25.00 | 21.83–49.99 | Base estimate is equivalent to 50% of vaccine retail price [54]. Upper value is the online retail price [54]. Lower estimate is manufacture price per dose [25, 55]. |
| **Programme costs** |  |  |  |
| School | 12.77 | 3.95–21.58 | Midpoint estimate between UK school-based LAIV delivery estimate [25, 55] and Australian school-based HPV programme estimate [56]. |
| Non-school programme | 26.01 | 20.05–43.90 | Based on weightings of PBS item 3 [57] (\$20.05) 75% and PBS item 23 (\$43.90) [58] 25%, as per previous influenza Pharmaceutical Benefits Advisory Committee public summary documents [46, 59]. Applied to those under 5 in the LAIV programme and to all receiving IIV. |
| Information payment | 6.00 | - | Additional payment from the Australian government to practitioners when vaccinating children under 7 [44]. Only applied to those under the age of 5. |
| **Influenza treatment costs** |  |  |  |
| Case | 43.90 | 20.05–84.90 | MBS item 23 - General Practitioner Attendances To Which No Other Item Applies Level B [58]. |
| Hospitalisation | 10,385.40 | 6,241.90–14,153.10 | Weighted AR-DRG for respiratory hospitalisations multiplied by the National Efficient Price [60–62]. Range represents minor and major complexity bounds within DRG. Details in Table S3. |

**Table S2.** Programme and vaccine cost breakdown per person vaccinated by age and programme, where values in brackets indicate low and high parameter inputs for sensitivity analyses. Costs are presented in 2024 Australian dollars.

| **Age group** | **LAIV** |  | **IIV** |  |
|  | **Programme cost** | **Vaccine cost** | **Programme cost** | **Vaccine cost** |
|---|---|---|---|---|
| **<1 year** | - | 25.00 (21.83–49.99) | 32.01 (26.05–49.90) | 10.00 (5.00-35.00) |
| **1–<5 years** | 32.01 (26.05–49.90) | 25.00 (21.83–49.99) | 32.01 (26.05–49.90) | 10.00 (5.00-35.00) |
| **5–<12 years** | 12.77 (3.95–21.58) | 25.00 (21.83–49.99) | 26.01 (20.05–43.90) | 10.00 (5.00-35.00) |
| **12–<18 years** | 12.77 (3.95–21.58) | 25.00 (21.83–49.99) | 26.01 (20.05–43.90) | 10.00 (5.00-35.00) |
| **18+ years** | - | - | 26.01 (20.05–43.90) | 10.00 (5.00-35.00) |

###### IIV delivery programme costs

Vaccine administration costs for IIV were estimated using methods aligned with previous PBAC recommendations surrounding influenza vaccination strategies [46, 59]. Vaccine administration costs in prior submissions [46, 59] were calculated as a weighted average of 75% MBS Item 3 ($20.05) [57] and 25% MBS item 23 ($43.90) [58]. This resulted in a vaccine programme cost of $26.01 per dose and was applied to vaccine doses applied to all ages receiving IIV.

###### Additional programme considerations

Programme costs for the preschool-aged group were assumed to be the same for LAIV and IIV strategies, as these would not be delivered by school-based programmes, and likely be delivered in general practice settings. An additional ‘information payment’ of $6 was added for children under 7, as per the recommendations from the Australian Government when completing a NIP schedule for a child under 7 [44]. This applied to both IIV and LAIV programmes for vaccinations in the preschool-aged group. This was not applied to the primary school group as the model was not separated by 1-year age bands, which may slightly underestimate the costs for the primary school vaccination strategies.

#### A.1.2 Influenza related costs

The cost for a non-hospitalised influenza case was $43.90, taken from MBS item 23, a general practitioner attendance, level B [58]. These costs were applied to modelled cases based on PCR notifications, and thus cases which did not seek care, did not incur health system costs. Cost for hospitalised influenza were based on Australian diagnostic related groups (DRGs) for respiratory hospitalisations, major and minor complexities multiplied by the National Efficient Price (Table S3) [60].

The latest DRG weights (version 12.0 [61]) are separated between major and minor complexities for a respiratory hospitalisation. Total numbers for each DRG level per year are available from the Australian Institute of Health and Welfare [62], however, it is unknown which level of complexity hospitalised influenza cases were within these categories. We weighted the DRG categories by the proportion of total cases within each of the severity levels in Australian hospitals in 2025 [62]. Of all respiratory DRGs, 52% were in the major complexity category (66,691/127,333) with the remaining 48% (60,642/127,333) as minor complexities. Hence, we used these proportions to estimate the cost per hospitalised case of influenza was $10,385.40. The lower bound was selected as the cost for a respiratory hospitalisation minor complexity, and the upper bound as respiratory hospitalisation, major complexity.

**Table S3.**
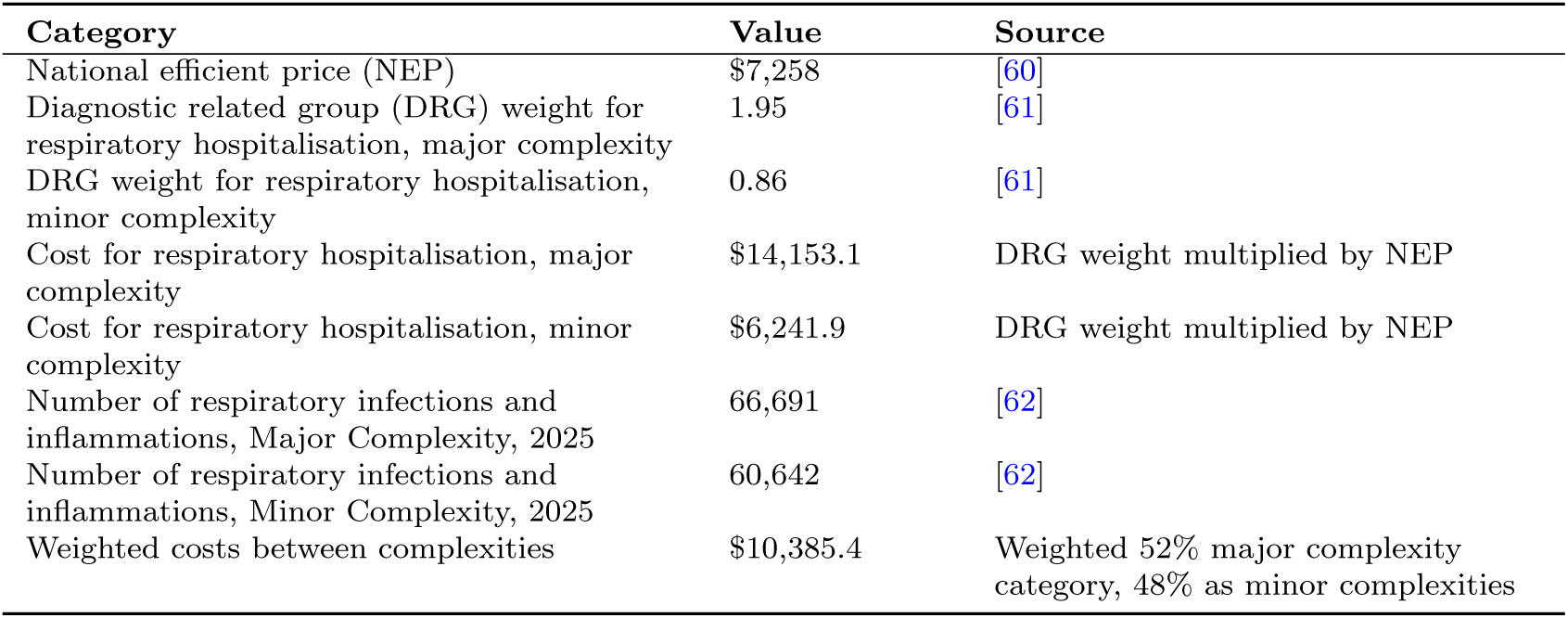
Australian hospitalisation costs in 2024 Australian dollars and associated calculations.

| **Category** | **Value** | **Source** |
|---|---|---|
| National efficient price (NEP) | \$7,258 | [60] |
| Diagnostic related group (DRG) weight for respiratory hospitalisation, major complexity | 1.95 | [61] |
| DRG weight for respiratory hospitalisation, minor complexity | 0.86 | [61] |
| Cost for respiratory hospitalisation, major complexity | \$14,153.1 | DRG weight multiplied by NEP |
| Cost for respiratory hospitalisation, minor complexity | \$6,241.9 | DRG weight multiplied by NEP |
| Number of respiratory infections and inflammations, Major Complexity, 2025 | 66,691 | [62] |
| Number of respiratory infections and inflammations, Minor Complexity, 2025 | 60,642 | [62] |
| Weighted costs between complexities | \$10,385.4 | Weighted 52% major complexity category, 48% as minor complexities |

#### A.1.3 Health outcomes

Baseline population utilities were obtained from age-specific population norms, measured from the EQ-5D-5L using Australian tariffs for those 18 years and older. Adolescent population norms exist for aged 11–17 [67], however, these do not include younger age groups and were measured using the CHU-9D, which would not be consistent with methods used for adults. Accordingly, these tariffs were not used. Instead, the mean of the adult population norms from the EQ-5D-5L survey were used for children aged 1–17 [45]. While this an oversimplification, it is common for Australian HTA submissions to use adult instruments and values for children [68]. All utility estimates are presented in Table S4.

##### Utility decrement

There are no known utility loss estimates for influenza or influenza-like illness in Australia which use current HR-QoL instruments [69]. Several studies [70, 71] in Australia have used the same source to determine utility loss [72]. Utility decrements for a case of influenza were estimated based on a study of H1N1 influenza cases in Spain where the estimated QALY losses for outpatient cases was 0.009 (0.007–0.011) and 0.031 (0.025– 0.037) for hospitalised patients [47]. This study was chosen as it has been used in prior PBAC submissions [46], likely as the only HRQoL study which separates hospitalised and non-hospitalised influenza patients.

**Table S4.**
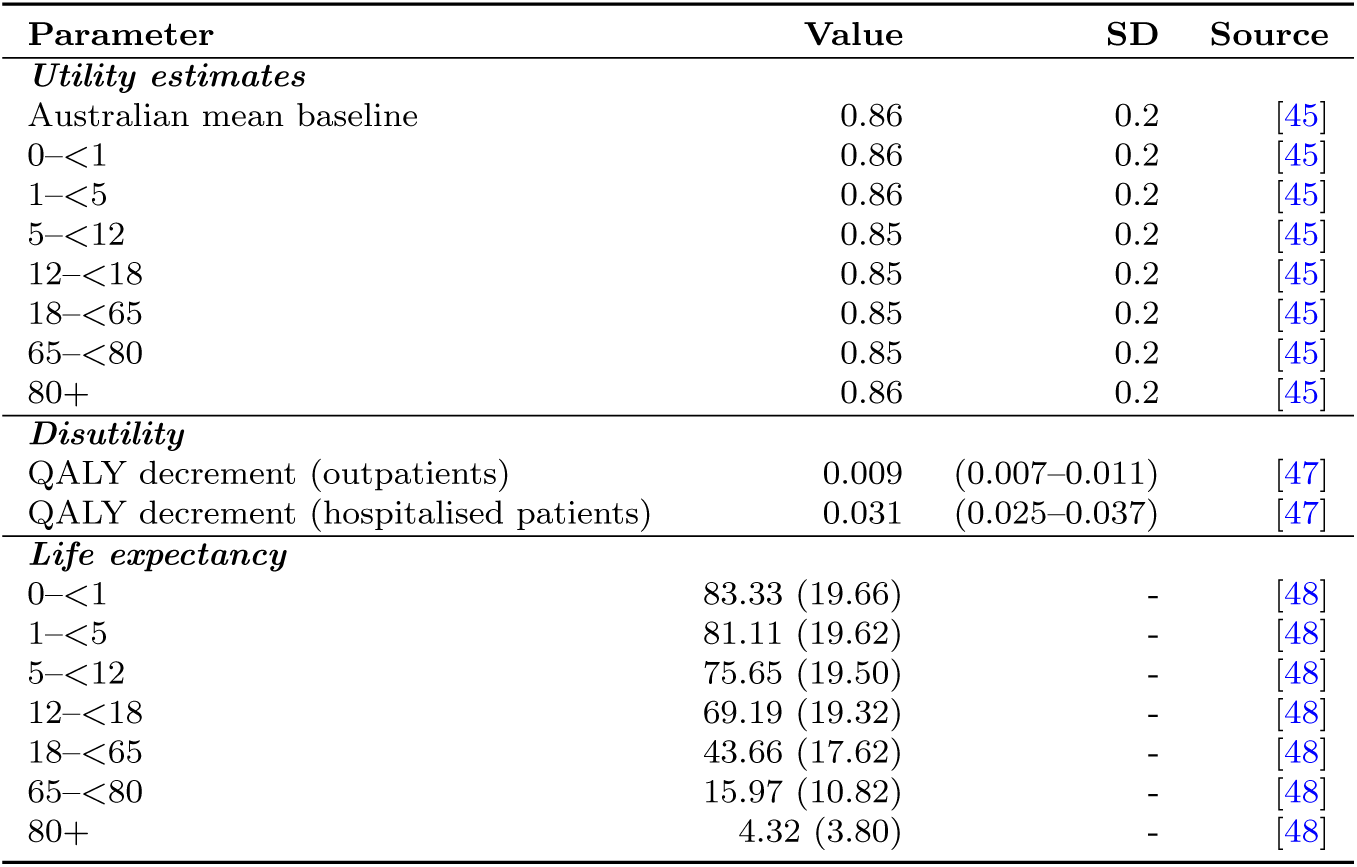
Health economic model inputs for utilities, disutilities, and life expectancy. Utility and disutility parameters were fitted with beta distributions. Life expectancy values in brackets represent discounted life years by 5% per PBAC guidelines [49]. SD: standard deviation; QALY: quality-adjusted life year.

##### Mortality

Future QALY losses from influenza deaths were calculated by applying the Australian quality-of-life norms by age, to estimate life expectancy based on Australian life tables [45, 48]. Future QALYs gained though averted mortality have been discounted to present time value using a 5% discount rate as recommended in the Australian PBAC guidelines [49]. Other health and cost outcomes occur over a single year and thus were not discounted.

### B Supplementary figures

**Fig. S1.**
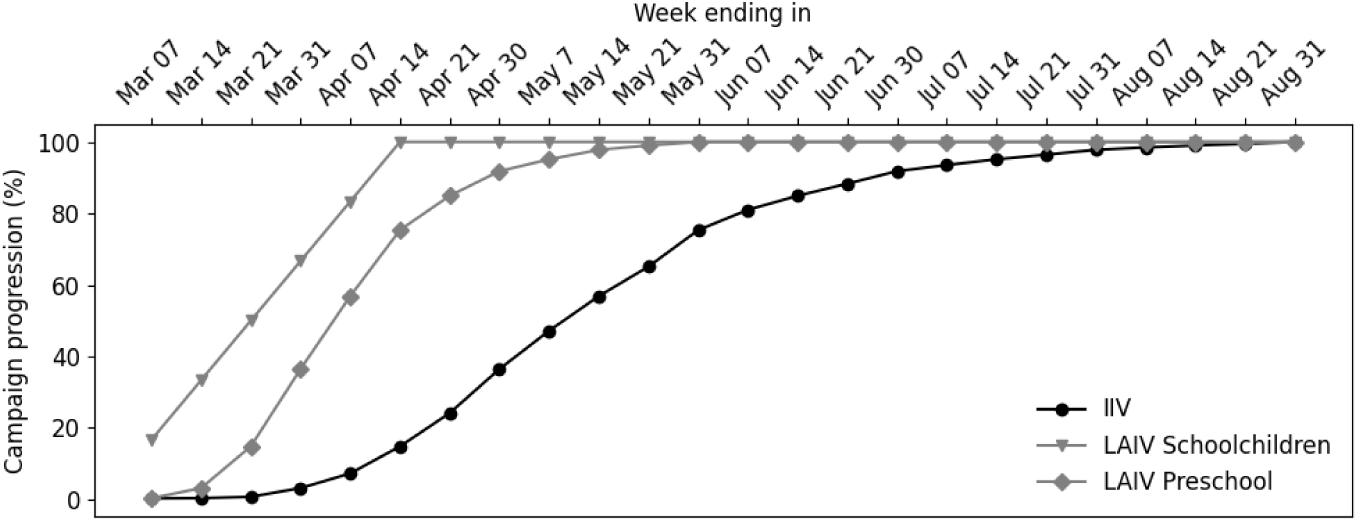
Progression of the modelled vaccination campaigns over time. Two vaccines are delivered: IIV over 24 weeks, and LAIV over 6 weeks (to primary and secondary school children) or over 12 weeks (to preschool-aged children).

**Fig. S2.**
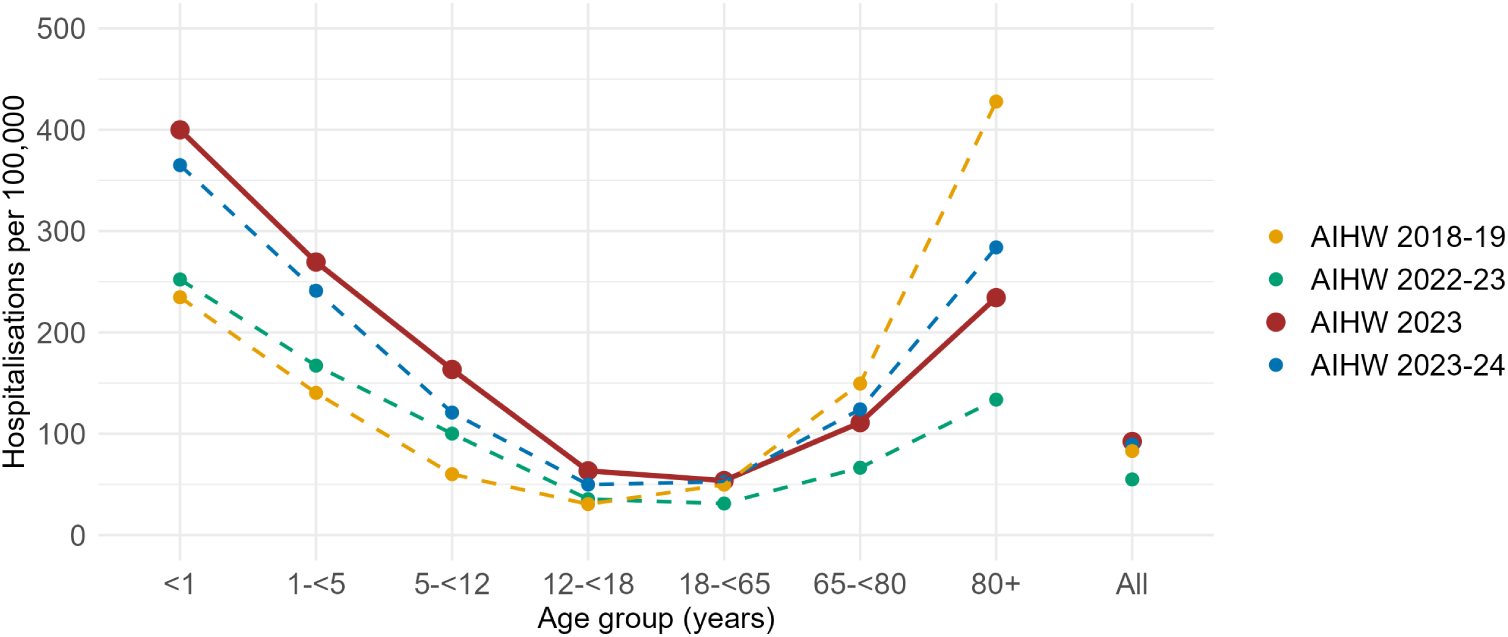
Influenza hospitalisations per 100,000 population by age group in Australia, by data source. We extracted data from the AIHW Principal Diagnosis data cubes (codes J09, J10, J10.1, and J10.8) for different years based on the available data at the time of analysis [73], and used the Australian Bureau of Statistics population estimate for the same time period to calculate the age-specific rate for each year. The years were 2018–19, 2022–23, and 2023–24. We additionally used the 2022–23 and 2023–24 datasets aggregated at 6-month intervals to calculate the 2023 calendar year estimates. The AIHW 2023 calendar year estimates (dark red points and solid line) were used in the final analysis by both modelling teams, and modelled influenza hospitalisations were aligned with these data.

**Fig. S3.**
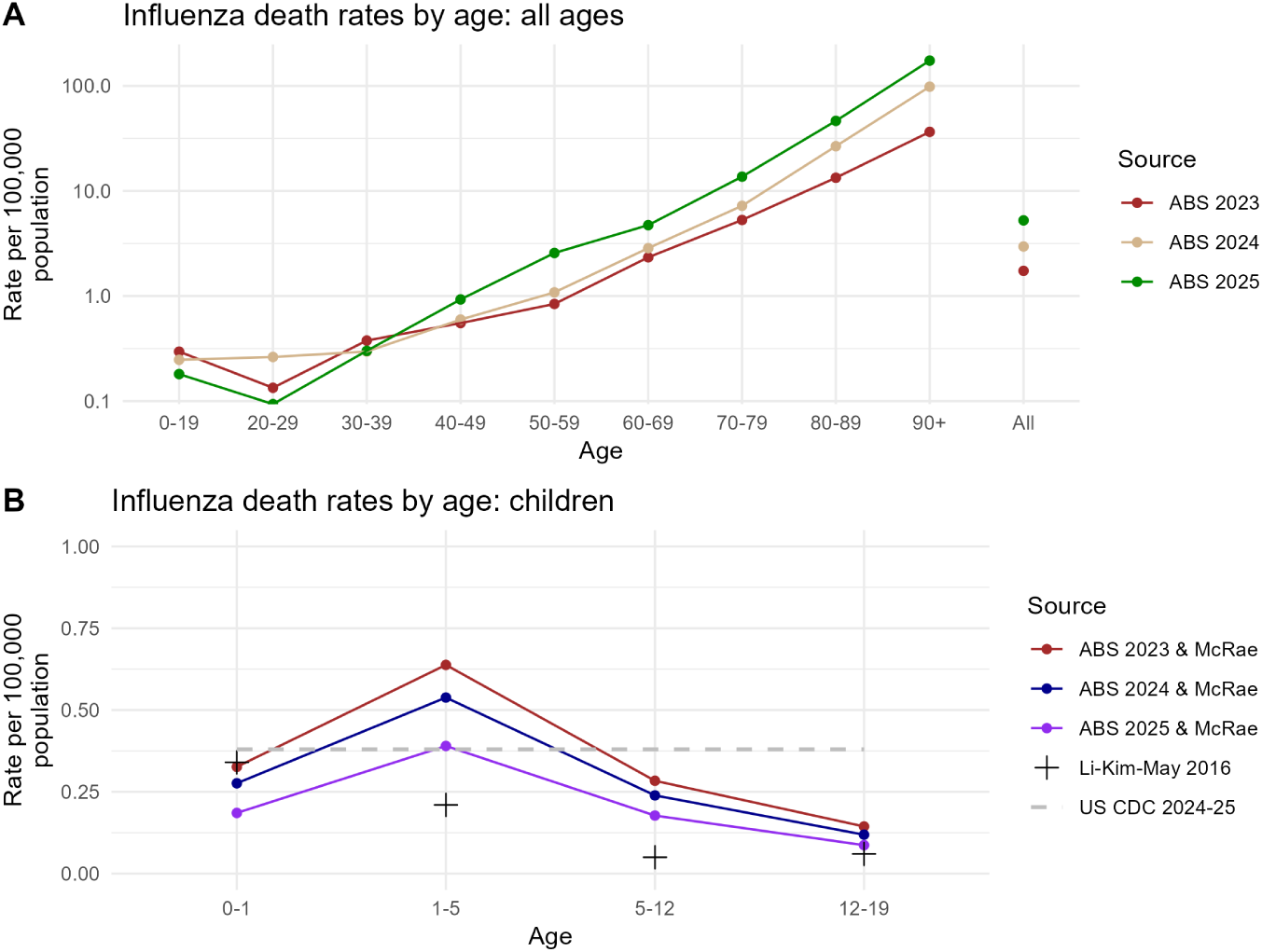
Influenza deaths per 100,000 population by age group. A) Age-specific influenza death rates for all age groups, obtained from the Australian Bureau of Statistics influenza deaths due to acute respiratory infections in Australia (coded to J09–J11) [40], and converted to age-specific rates using ABS population estimates for the same year [74]. B) **Estimated influenza death rates by age in children.** Here we applied the age-specific proportions of influenza deaths in child age groups across the years 2018–2023 reported in McRae et al. 2025 [41], to the death rate for 0–19-year-old children shown in panel A. As a validation, this was compared to the US CDC estimated influenza death rate in 0–*<*18-year-old children for the 2024–25 season [75], and estimated influenza death rates in Australian children for the years 2006–2013 from Li-Kim-Moy et al. 2017 [76]. Modelled influenza deaths for both teams are aligned with the estimated deaths for 2023 for adults (panel A) and children (panel B).

**Fig. S4.**
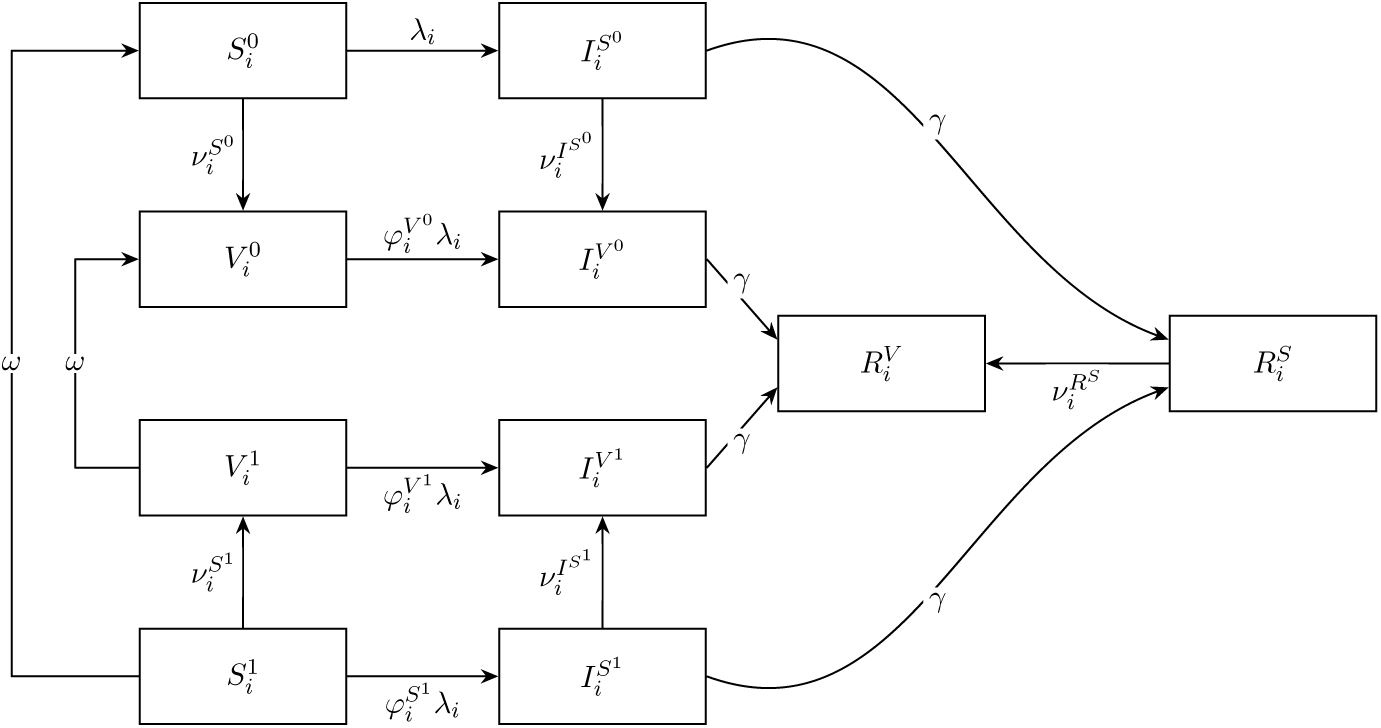
University of Melbourne influenza transmission model epidemiological structure. The population is stratified by disease state (*S*: Susceptible; *I*: Infectious; and *R*: Recovered/Immune) and immunity status (*S*^0^: Unvaccinated without prior immunity; *V* ^0^: Vaccinated without prior immunity; *S*^1^: Unvaccinated with prior immunity; *V* ^1^: Vaccinated with prior immunity). Each compartment is further stratified by age class, denoted by *i*. Figure reproduced from Boksenbojm et al. [20].

**Fig. S5.**
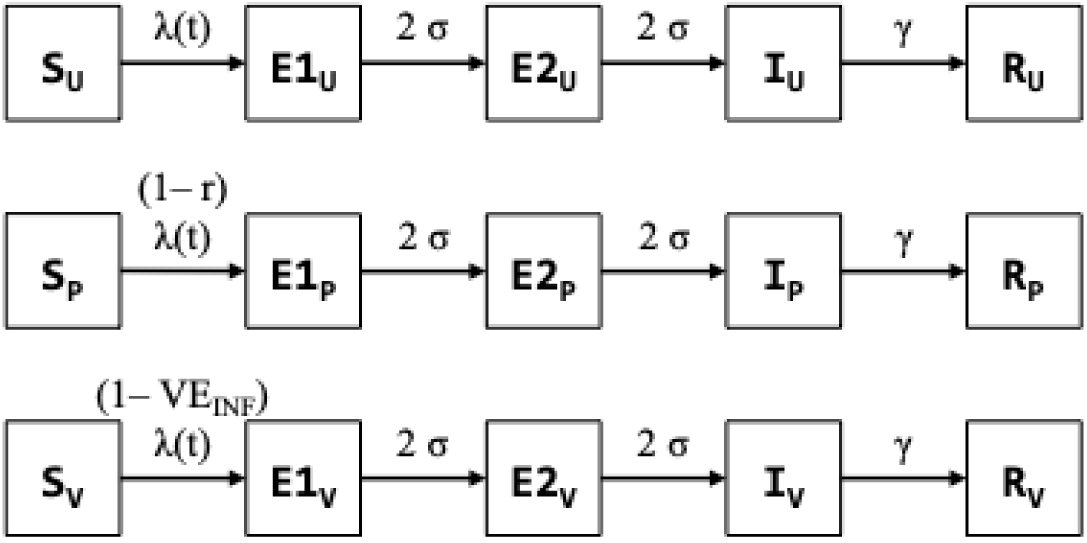
UNSW Sydney influenza transmission model epidemiological structure. The population is stratified by disease state (*S*: Susceptible; *E*: Exposed; *I*: Infectious; and *R*: Recovered/Immune) and immunity status (denoted by subscripts *U* : Unvaccinated without prior immunity; *P* : Unvaccinated with prior immunity; *V* : Vaccinated). Each compartment is further stratified by age class. Figure reproduced from Leung et al. [28].

**Fig. S6.**
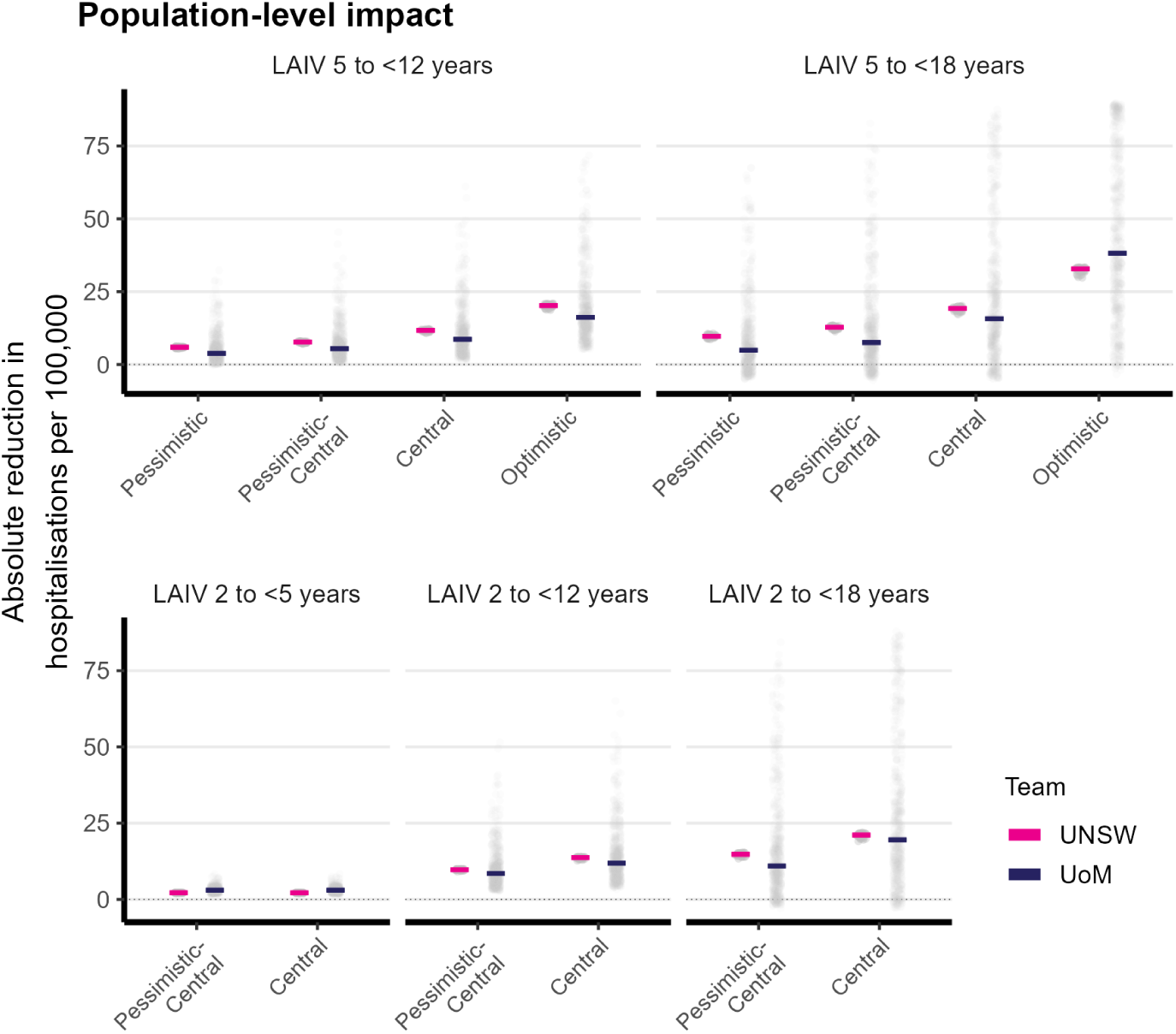
Modelled absolute reduction in population-level hospitalisations. Impact is expressed as per 100,000 individuals for the school-based LAIV scenarios (upper row), and the scenarios including preschool-aged children (lower row). Modelled impact is shown across the population, for four different effectiveness and coverage scenarios (Pessimistic, Pessimistic-Central, Central, and Optimistic), and for two modelling teams, UNSW (pink) and UoM (navy). For UNSW, grey dots represent the outcomes of 40 model realisations across parameter uncertainty. For UoM, each grey dot represents the median of outcomes from 50 stochastic model realisations of a single parameter vector (of 518). Coloured bars represent the median across grey dots. Results presented in terms of percentage impact are shown in Figure 3.

**Fig. S7.**
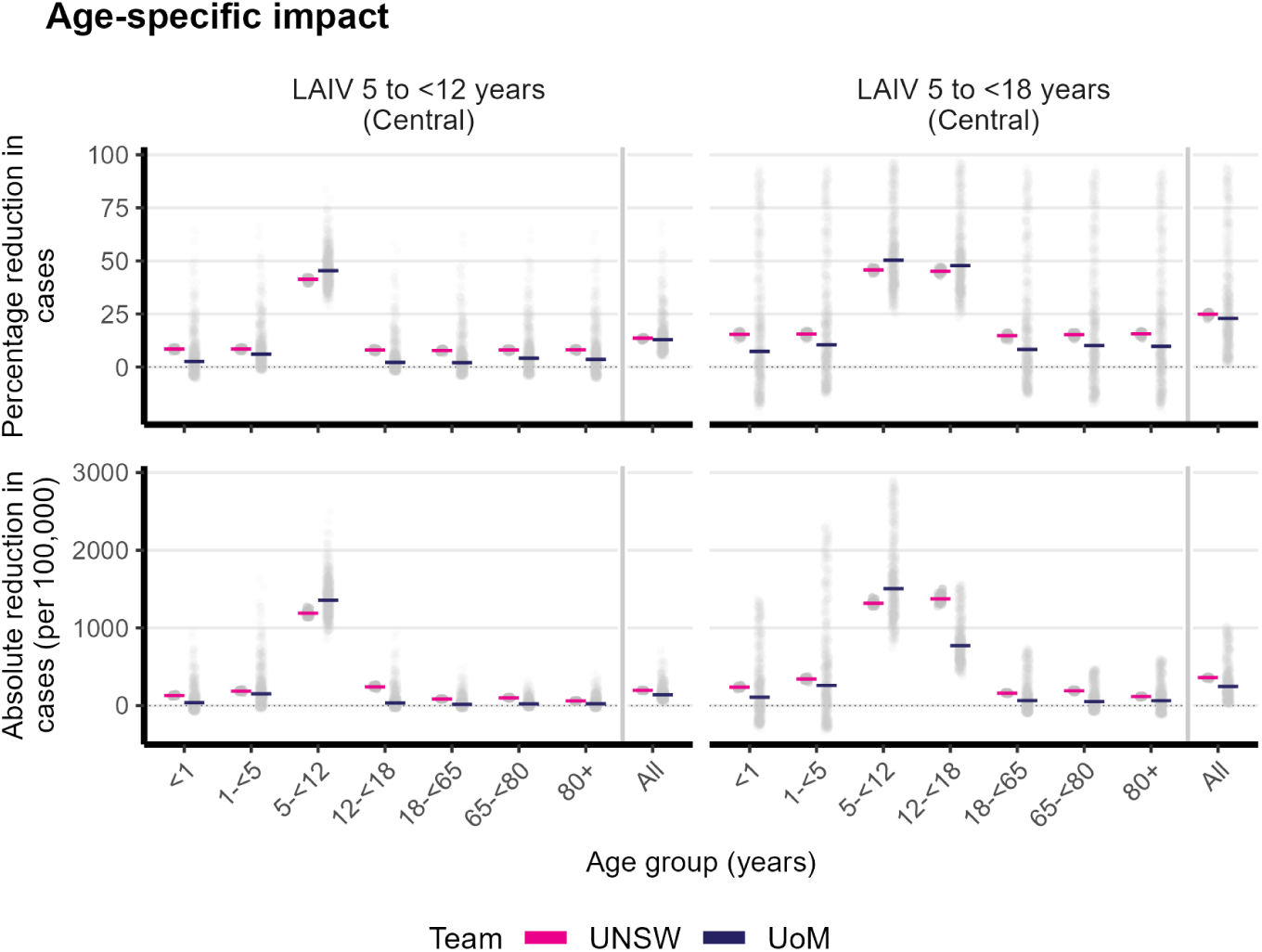
Estimated age-specific impact of the school-based LAIV programmes for the Central coverage and effectiveness scenario, in terms of reductions in cases. Impact is shown as both the percentage reduction in cases (upper row) and the absolute reduction in cases per 100,000 population in each age group (lower row), and for both a primary school only programme (left hand panels) and a programme targeting both primary and secondary school children (right hand panels). The x-axis represents the modelled age groups in years. Results are shown for the two modelling teams, UNSW (pink) and UoM (navy). For UNSW, grey dots represent the outcomes of 40 model realisations across parameter uncertainty. For UoM, each grey dot represents the median of outcomes from 50 stochastic model realisations of a single parameter vector (of 518). Coloured bars represent the median across grey dots. Results in terms of hospitalisations are shown in Figure 4.

**Fig. S8.**
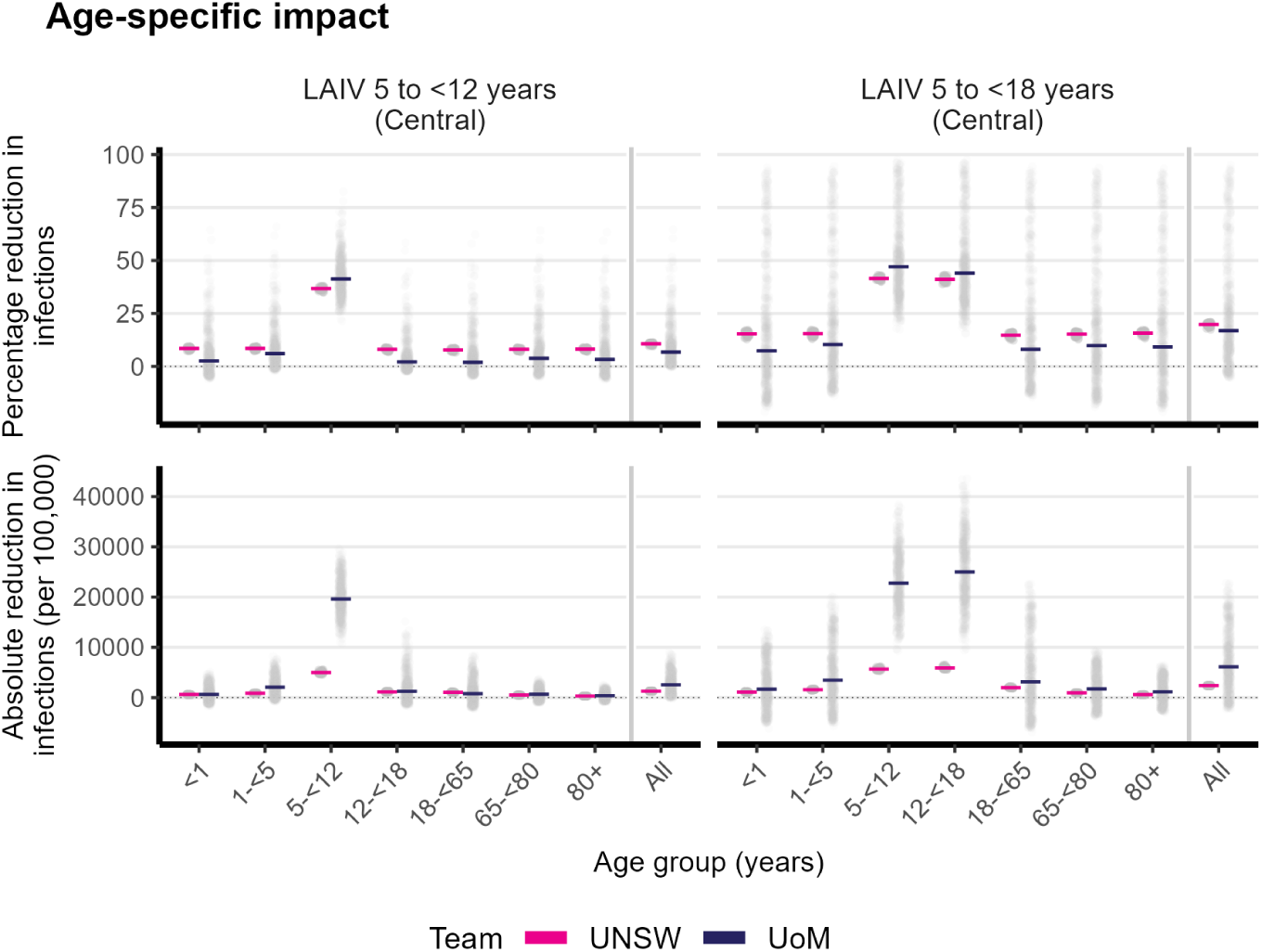
Estimated age-specific impact of the school-based LAIV programmes for the Central coverage and effectiveness scenario, in terms of reductions in infections. Impact is shown as both the percentage reduction in infections (upper row) and the absolute reduction in infections per 100,000 population in each age group (lower row), and for both a primary school only programme (left hand panels) and a programme targeting both primary and secondary school children (right hand panels). The x-axis represents the modelled age groups in years. Results are shown for the two modelling teams, UNSW (pink) and UoM (navy). For UNSW, grey dots represent the outcomes of 40 model realisations across parameter uncertainty. For UoM, each grey dot represents the median of outcomes from 50 stochastic model realisations of a single parameter vector (of 518). Coloured bars represent the median across grey dots. Results in terms of hospitalisations are shown in Figure 4.

**Fig. S9.**
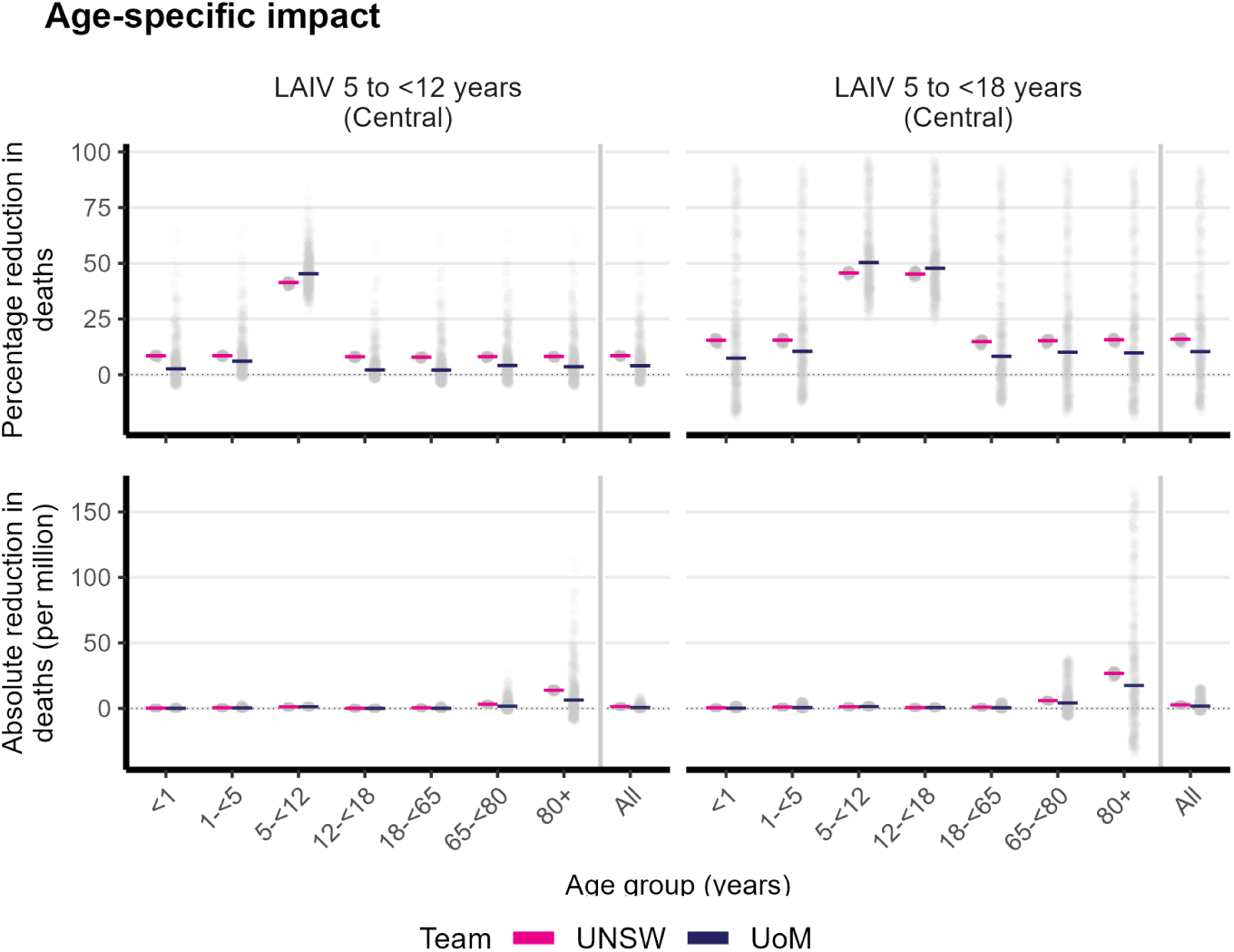
Estimated age-specific impact of the school-based LAIV programmes for the Central coverage and effectiveness scenario, in terms of reductions in deaths. Impact is shown as both the percentage reduction in deaths (upper row) and the absolute reduction in deaths per million population in each age group (lower row), and for both a primary school only programme (left hand panels) and a programme targeting both primary and secondary school children (right hand panels). The x-axis represents the modelled age groups in years. Results are shown for the two modelling teams, UNSW (pink) and UoM (navy). For UNSW, grey dots represent the outcomes of 40 model realisations across parameter uncertainty. For UoM, each grey dot represents the median of outcomes from 50 stochastic model realisations of a single parameter vector (of 518). Coloured bars represent the median across grey dots. Results in terms of hospitalisations are shown in Figure 4.

**Fig. S10.**
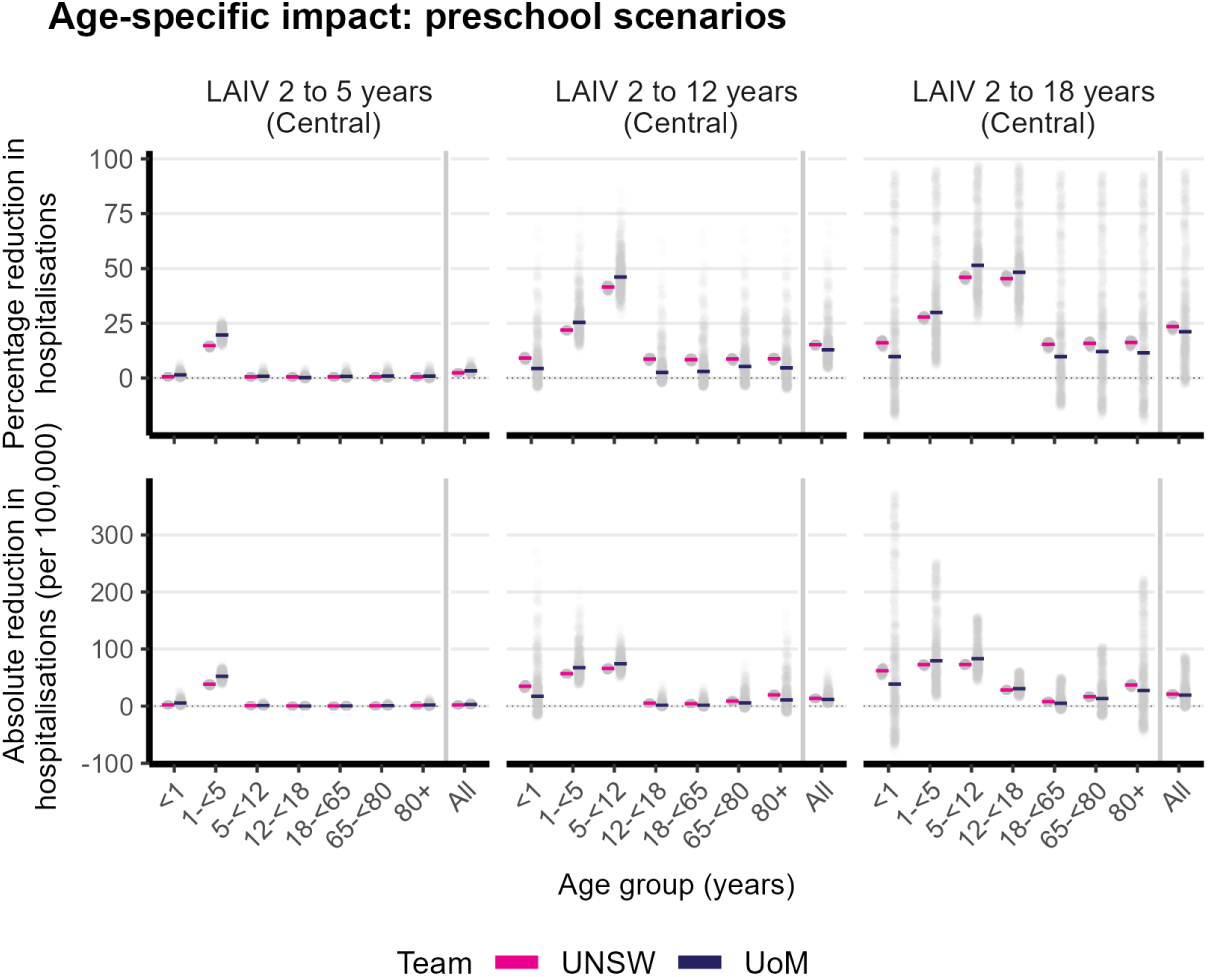
Estimated age-specific impact of LAIV programmes that include preschool children for the Central coverage and effectiveness scenario, in terms of reductions in hospitalisations. Impact is shown as both the percentage reduction in hospitalisations (upper row) and the absolute reduction in hospitalisations per 100,000 population (lower row), and for three programmes: children aged 2–*<*5 years (preschool-aged), children aged 2–*<*12 years (preschool-aged and primary school), and children aged 2–*<*18 years (preschool-aged, primary, and secondary school). Results are shown for the two modelling teams, UNSW (pink) and UoM (navy). For UNSW, grey dots represent the outcomes of 40 model realisations across parameter uncertainty. For UoM, each grey dot represents the median of outcomes from 50 stochastic model realisations of a single parameter vector (of 518). Coloured bars represent the median across grey dots.

**Fig. S11.**
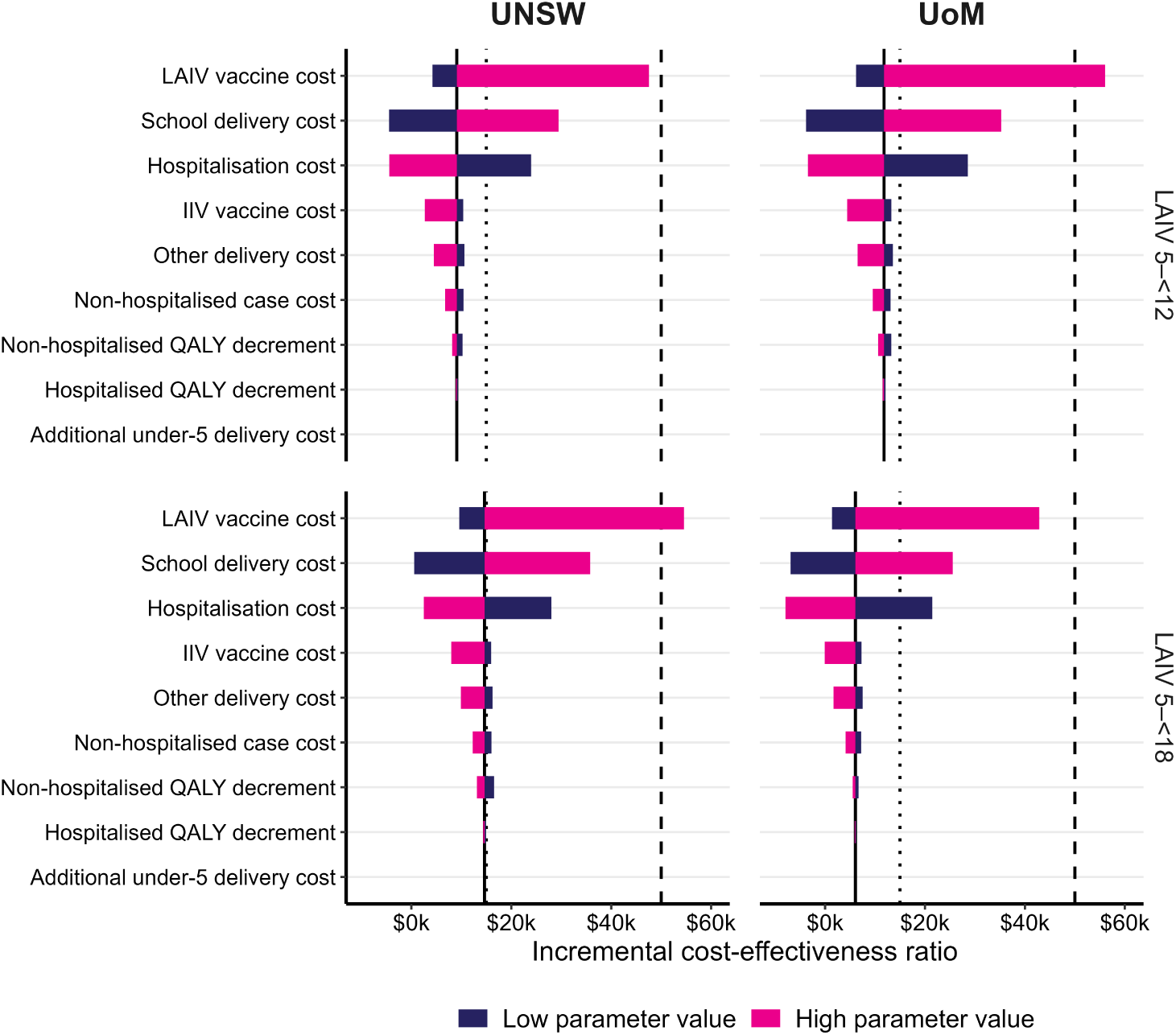
Tornado diagram of one-way sensitivity analyses of parameters for primary school and combined primary and high school strategies using the Central scenario. The vertical line represents the willingness-to-pay threshold of $50,000/QALY gain (dashed) and $15,000/QALY gain (dotted). The most impactful parameters were the cost of the vaccine, the cost of the school-based delivery, and the cost of hospitalised influenza cases.

**Fig. S12.**
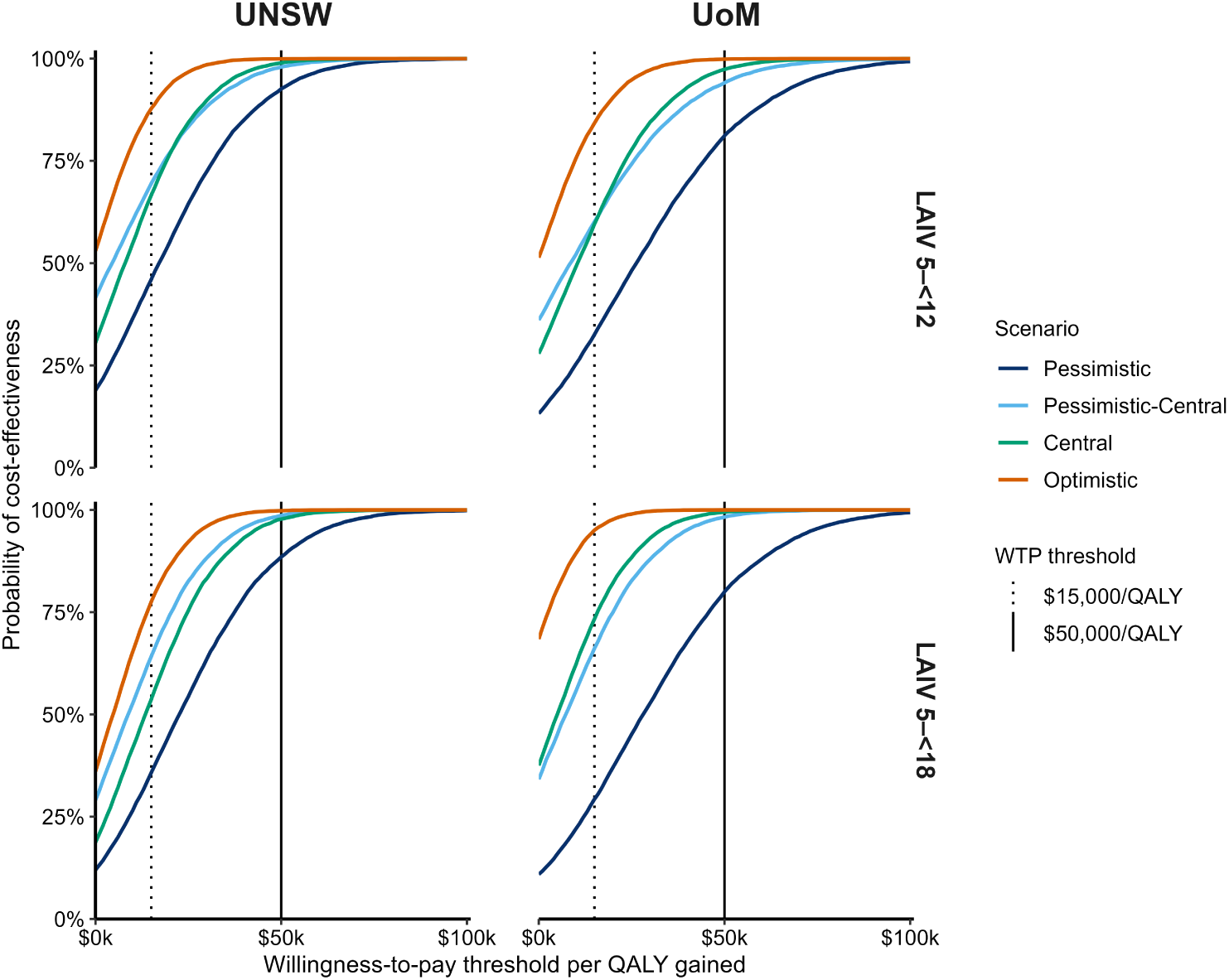
Cost-effectiveness acceptability curves for Pessimistic, Pessimistic-Central, Central, and Optimistic modelling scenarios, pairwise to Baseline for primary school and combined primary and high school scenarios based on the mean of epidemiological model realisations (i.e. incorporating economic uncertainty only). In the Pessimistic scenario, both the primary and combined primary and high school strategies were considered cost-effective at the $50,000/QALY gain threshold. Under the Optimistic scenario, the interventions were highly cost-effective. The Pessimistic-Central scenario appeared slightly more cost-effective than the Central scenario, although this was very marginal. In this scenario, there were lower health gains and lower costs than the Central scenario. Results were similar across models.

**Fig. S13.**
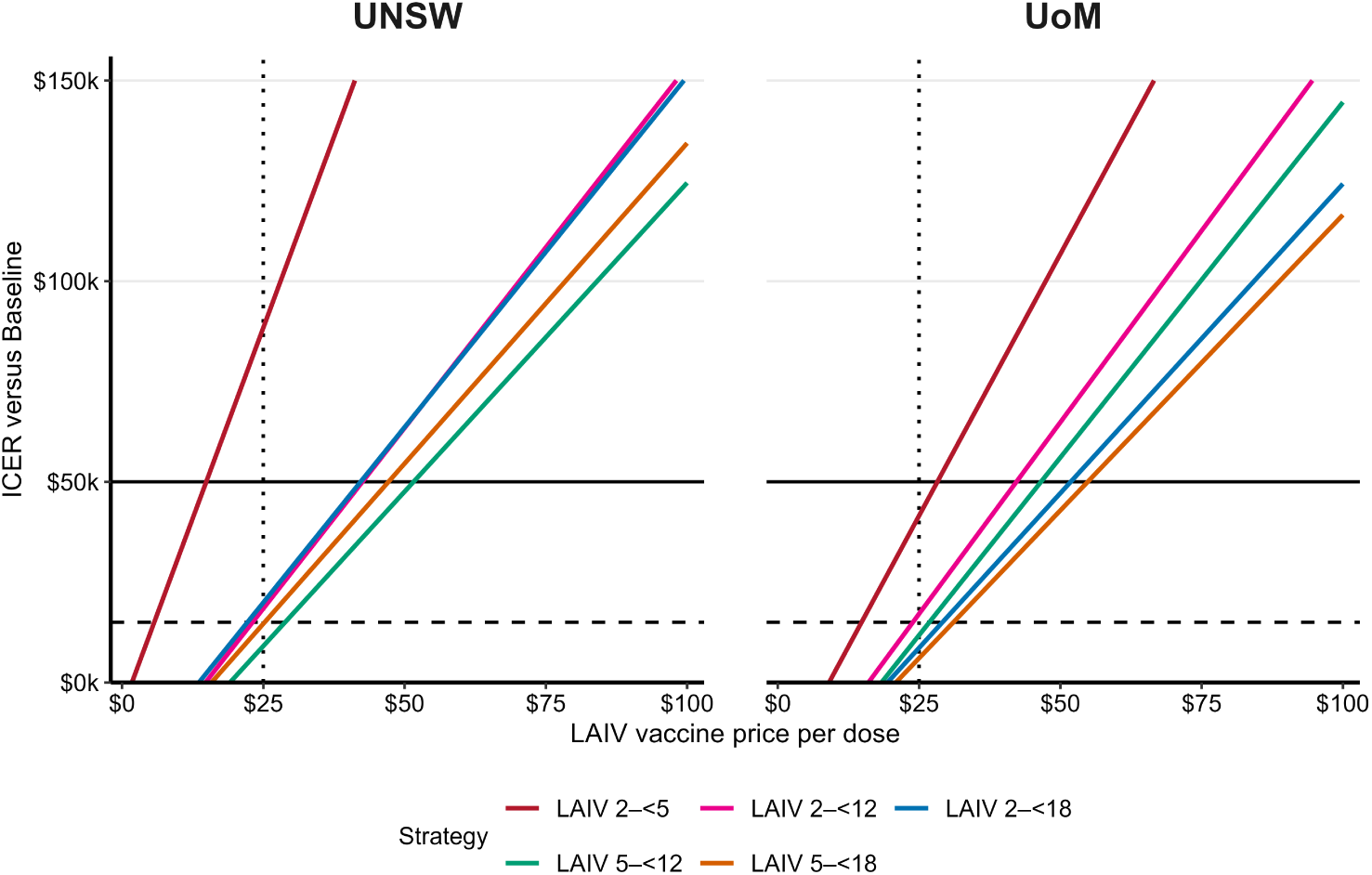
Threshold analysis of vaccine price of LAIV across all Central scenarios for LAIV programmes compared to the Baseline scenario. The vertical lines represent the base case LAIV price used in both models with horizontal lines representing the willingness-to-pay threshold of $50,000/QALY gained (solid) and $15,000/QALY gain (dashed). For the primary school programme, the vaccine price could reach a price of $52 (UNSW) and $47 (UoM) and still be considered cost-effective. For the combined primary and secondary school programme, the vaccine price could reach $47 (UNSW) and $55 (UoM) per dose while remaining cost-effective.

**Fig. S14.**
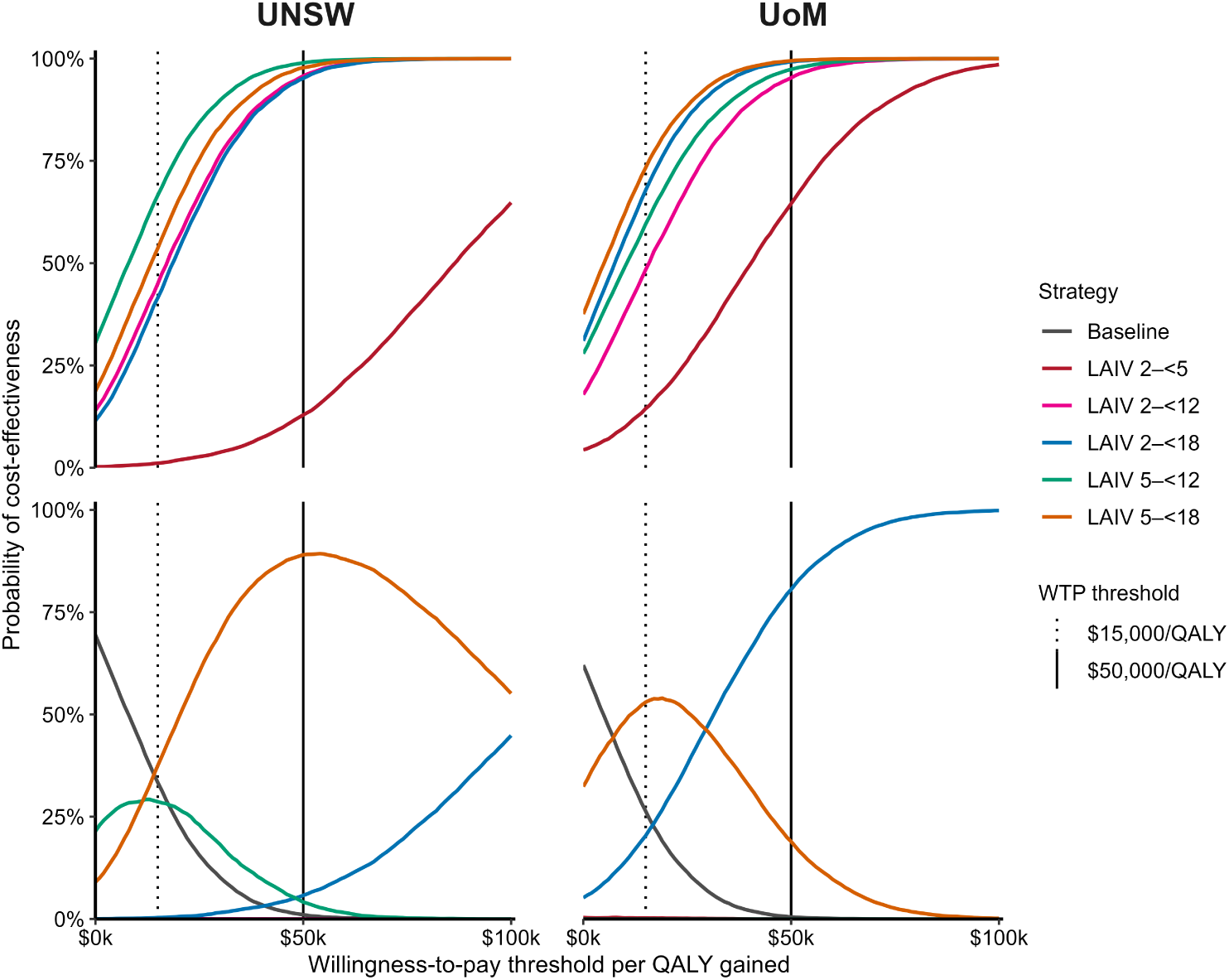
Cost-effectiveness acceptability curves using results from probabilistic sensitivity analyses based on the mean of total cumulative outcomes from all epidemiological model realisations. Cost-effectiveness acceptability curves for LAIV programmes are compared pairwise to Baseline (panels A and B) and incrementally to each other (panels C and D). The vertical lines represents a willingness-to-pay of $50,000 per QALY gained (solid) and $15,000/QALY gained (dashed).

**Fig. S15.**
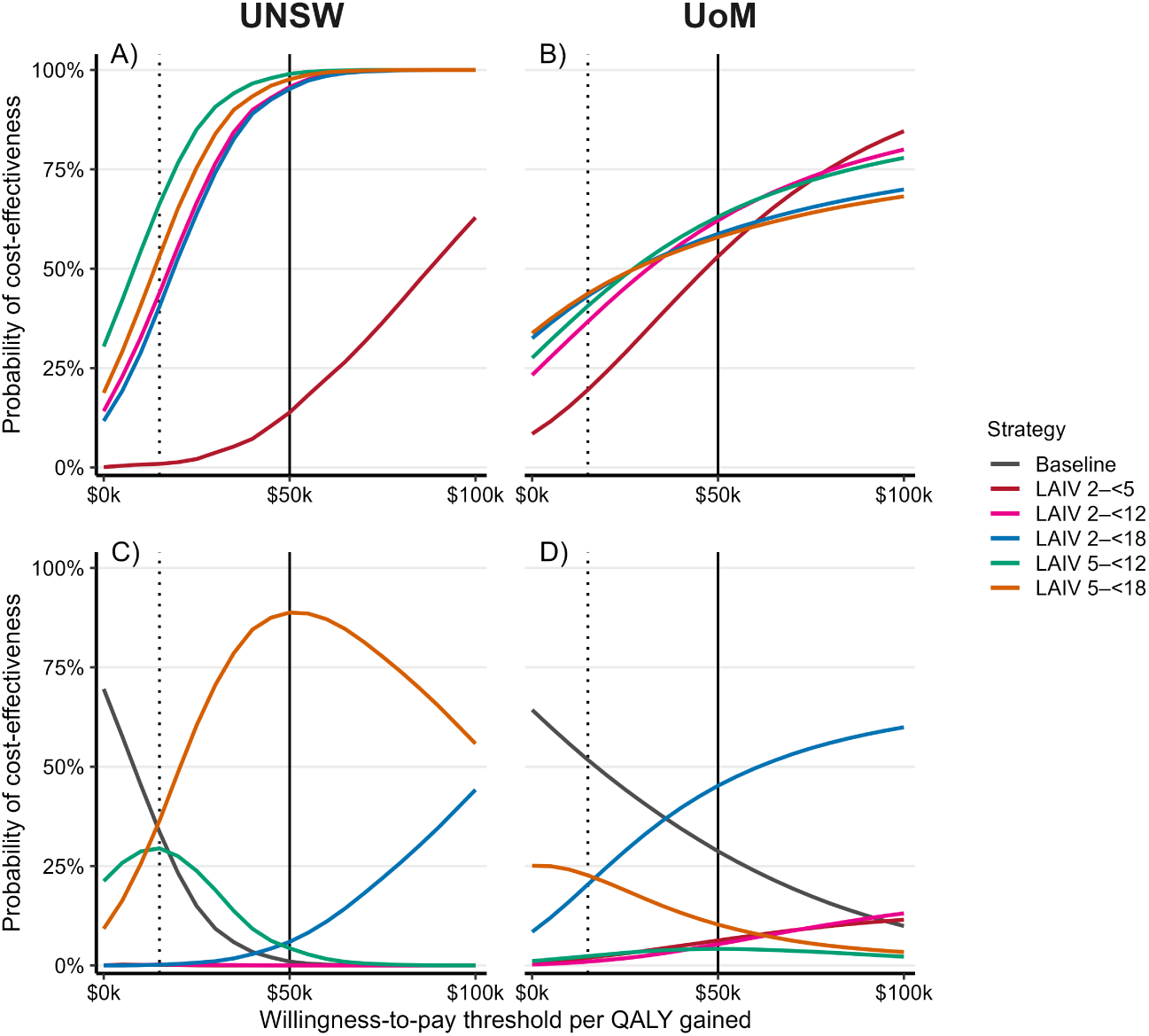
Cost-effectiveness acceptability curves using results from probabilistic sensitivity analyses of each Central scenario from UNSW and UoM models, based on total cumulative outcomes of all epidemiological model realisations. LAIV programmes are compared pairwise to Baseline (panels A and B) and incrementally to each other (panels C and D). The vertical lines represents a willingness-to-pay of $50,000 per QALY gained (solid) and $15,000/QALY gained (dashed)

**Fig. S16.**
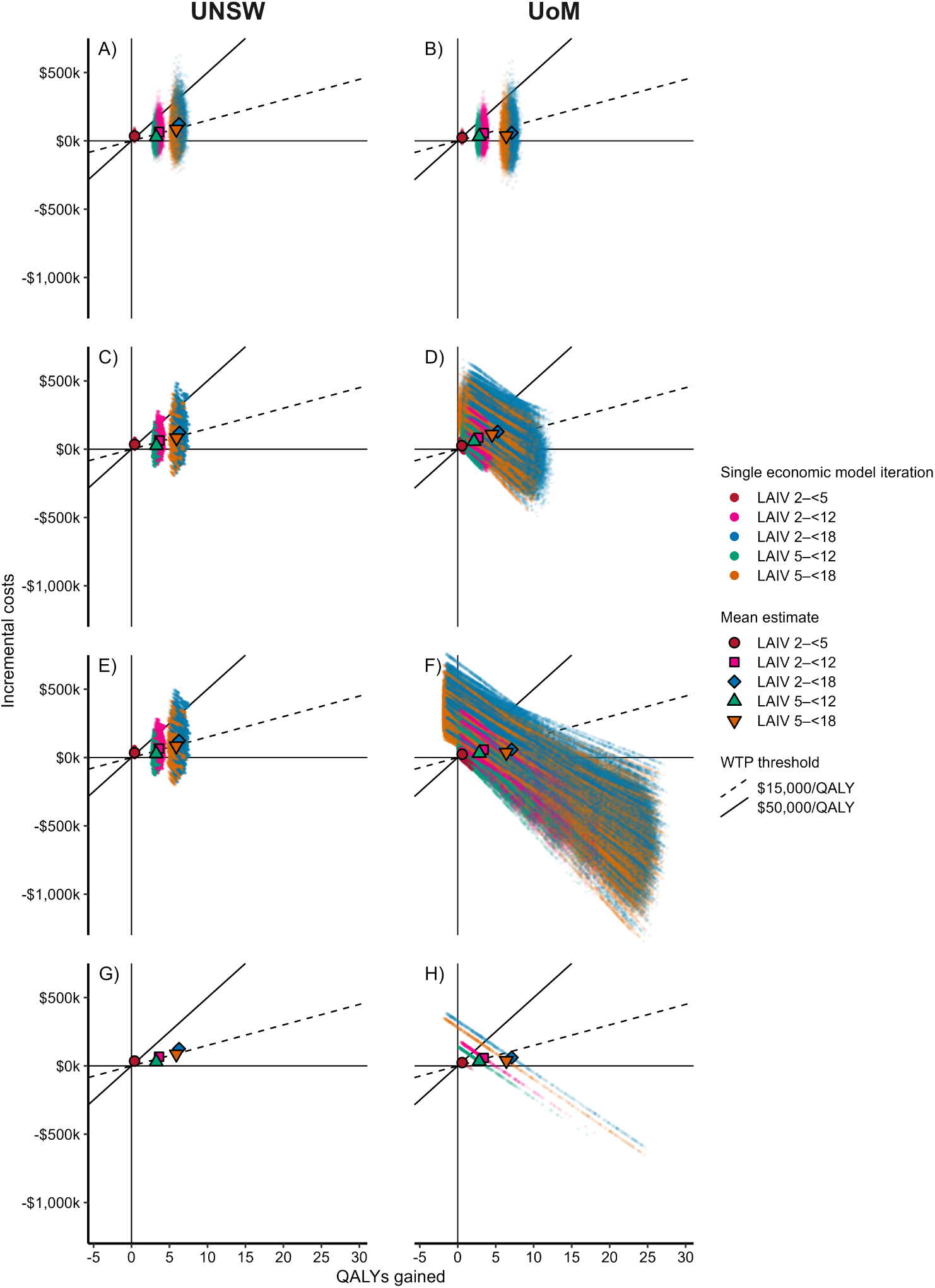
Cost-effectiveness planes from results of probabilistic sensitivity analyses of each Central scenario from UNSW and UoM models. Results shown using the mean of epidemiological model outcomes (panels A and B), only epidemiological model outcomes within the IQR (panels C and D) and all epidemiological model outcomes (panels E and F). Panels G and H show results using all epidemiological model outcomes, and no economic uncertainty, Central scenarios, from UNSW and UoM models. The diagonal lines represent willingness-to-pay thresholds of $50,000 per QALY gained (solid) and $15,000/QALY gained (dashed).

**Fig. S17.**
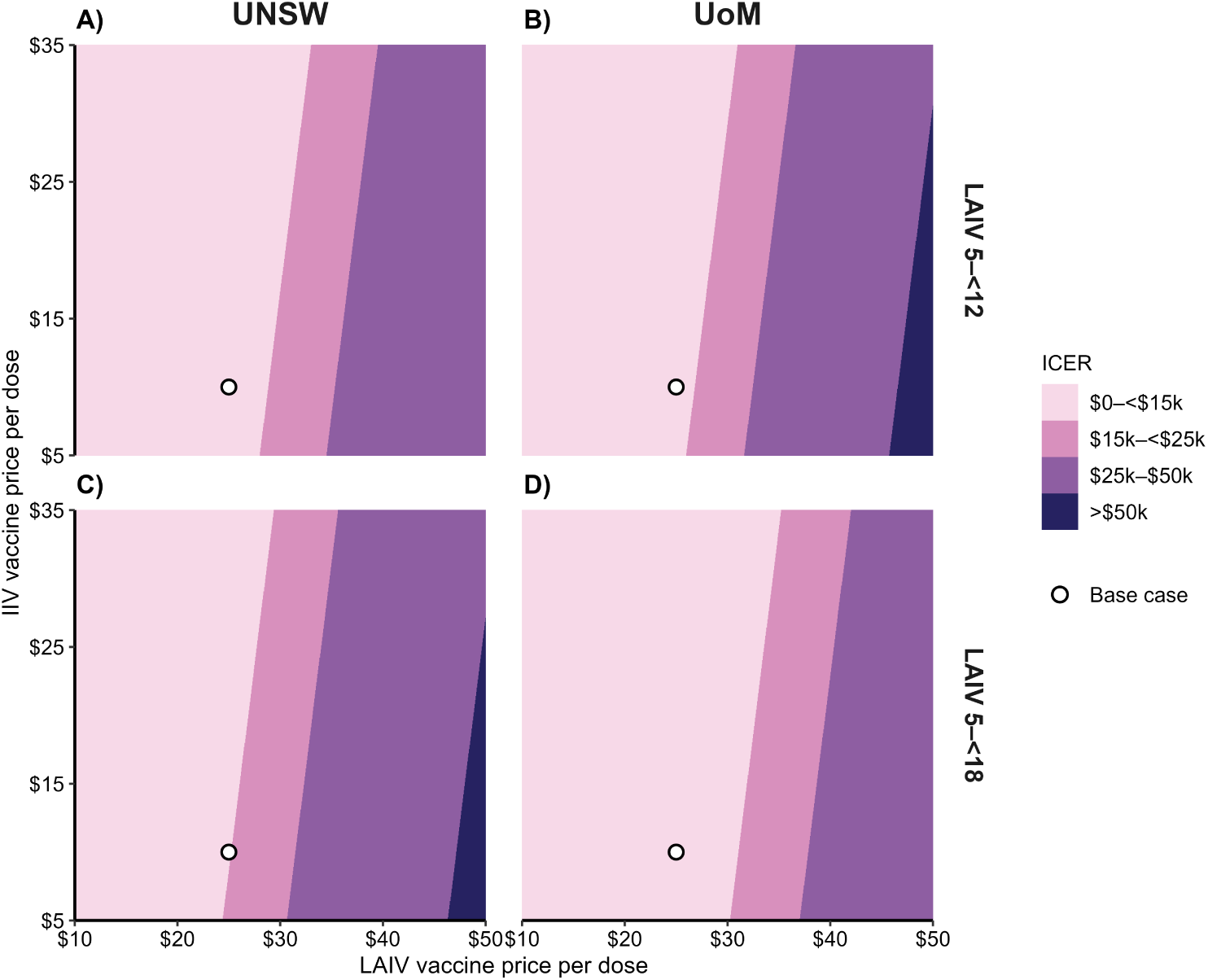
Two-way sensitivity analyses of the vaccine price of the LAIV vaccine and IIV vaccine for primary school (A and B) and combined primary and secondary school strategies (C and D) using the mean of epidemiological outcomes. Coloured blocks represent ranges of cost-effectiveness thresholds. The white circles indicate the base case inputs for the vaccine prices, and corresponding incremental cost-effectiveness ratios. Results indicate that the ICER is sensitive to the price of the LAIV price, and far less sensitive to the vaccine price of the IIV.

### C Supplementary tables

**Table S5.** Vaccination coverage by scenario and age group. Pink cells indicate LAIV implementation.

|  | Baseline<sup>∧</sup> | Pessimistic<sup>†</sup> |  | Central<sup>†</sup> |  |  |  |  | Optimistic<sup>†</sup> |  |
|  |  | LAIV<br>5–<12 | LAIV<br>5–<18 | LAIV<br>5–<12 | LAIV<br>5–<18 | LAIV<br>2–<5 | LAIV<br>2–<12 | LAIV<br>2–<18 | LAIV<br>5–<12 | LAIV<br>5–<18 |
|---|---|---|---|---|---|---|---|---|---|---|
| <1 years | 15% | 15% | 15% | 15% | 15% | 15% | 15% | 15% | 15% | 15% |
| 1–<2 years | 15% | 15% | 15% | 15% | 15% | 15% | 15% | 15% | 15% | 15% |
| 2–<5 (preschool) | 15% | 15% | 15% | 15% | 15% | 40% | 40% | 40% | 15% | 15% |
| 5–<12 (primary school) | 10% | 40% | 40% | 60% | 60% | 10% | 60% | 60% | 80% | 80% |
| 12–<18 (secondary school) | 10% | 10% | 40% | 10% | 60% | 10% | 10% | 60% | 10% | 80% |
| 18–<65 | 20% | 20% | 20% | 20% | 20% | 20% | 20% | 20% | 20% | 20% |
| 65–<80 | 55% | 55% | 55% | 55% | 55% | 55% | 55% | 55% | 55% | 55% |
| ≥80 | 55% | 55% | 55% | 55% | 55% | 55% | 55% | 55% | 55% | 55% |

<sup>∧</sup> Baseline informed by data from NCIRS.
<sup>†</sup> Informed by data from rollout of UK school-based programme.

**Table S6.** Annual population-level events averted for each modelling team (UNSW and UoM), for each of cases (per 100,000 population), hospitalisations (per 100,000 population) and deaths (per million population), and for each LAIV programme and scenario. Point estimates represent the median averted events, and values in parentheses represent the interquartile range. Population-level impact expressed as a percentage reduction is shown in Table 1.

|  | **UNSW** |  |  | **UoM** |  |  |
| **Scenario** | **Cases** | **Hospitalisations** | **Deaths** | **Cases** | **Hospitalisations** | **Deaths** |
|---|---|---|---|---|---|---|
| ***Pessimistic*** |  |  |  |  |  |  |
| LAIV 5–<12 | 99.6 (94.3, 100.9) | 5.9 (5.6, 6.1) | 0.7 (0.6, 0.7) | 64.6 (23.7, 96) | 3.8 (0.3, 6.7) | 0.2 (-0.5, 0.8) |
| LAIV 5–<18 | 184.7 (171.3, 189.9) | 9.7 (8.8, 10) | 1.3 (1.2, 1.4) | 91.2 (-7.4, 176) | 4.9 (-4, 12.6) | 0.2 (-1.7, 1.9) |
| ***Pessimistic-Central*** |  |  |  |  |  |  |
| LAIV 5–<12 | 129.1 (124.9, 130.7) | 7.7 (7.2, 7.9) | 0.9 (0.8, 1) | 87.6 (36.5, 121.4) | 5.5 (1.1, 8.5) | 0.4 (-0.5, 1) |
| LAIV 5–<18 | 239.7 (226.9, 242.9) | 12.7 (11.7, 13.1) | 1.8 (1.6, 1.9) | 130.1 (6.9, 239.2) | 7.5 (-3.7, 17.8) | 0.6 (-1.9, 2.8) |
| LAIV 2–<5 | 24.6 (6.5, 26.4) | 2.2 (2.1, 2.2) | 0.1 (0.1, 0.1) | 29.1 (18.1, 35) | 3 (1.9, 3.6) | 0.2 (0, 0.3) |
| LAIV 2–<12 | 152.5 (135.5, 154.1) | 9.8 (9.3, 9.9) | 1.1 (1, 1.1) | 116.3 (56.5, 155.6) | 8.5 (3.3, 12) | 0.6 (-0.4, 1.3) |
| LAIV 2–<18 | 262.7 (249.1, 265.8) | 14.8 (13.8, 15.1) | 1.9 (1.7, 2) | 162 (29.1, 274.7) | 11 (-1.4, 21.5) | 0.9 (-1.8, 3.2) |
| ***Central*** |  |  |  |  |  |  |
| LAIV 5–<12 | 196.8 (191.3, 198.8) | 11.7 (11, 12) | 1.4 (1.3, 1.5) | 139.1 (63.2, 190) | 8.7 (2.3, 13.4) | 0.7 (-0.6, 1.7) |
| LAIV 5–<18 | 360.5 (344.2, 365.3) | 19.2 (17.6, 19.6) | 2.7 (2.4, 2.8) | 247.1 (31.1, 447.6) | 15.7 (-3.8, 34.9) | 1.8 (-2.4, 5.8) |
| LAIV 2–<5 | 24.5 (6.4, 26.3) | 2.1 (2.1, 2.2) | 0.1 (0.1, 0.1) | 29.1 (18.1, 35) | 3 (1.9, 3.6) | 0.2 (0, 0.3) |
| LAIV 2–<12 | 218.9 (202.2, 221) | 13.7 (12.9, 13.9) | 1.6 (1.4, 1.6) | 168.8 (82.6, 222.5) | 11.9 (4.5, 16.8) | 0.9 (-0.5, 2) |
| LAIV 2–<18 | 380.8 (367.5, 384.8) | 21.1 (19.6, 21.5) | 2.8 (2.5, 2.9) | 285.9 (52.6, 480.7) | 19.5 (-1.3, 38.5) | 2.1 (-2.4, 6.4) |
| ***Optimistic*** |  |  |  |  |  |  |
| LAIV 5–<12 | 337.2 (327.5, 341) | 20.2 (18.8, 20.5) | 2.5 (2.2, 2.7) | 241.7 (130.4, 320.9) | 16.2 (6.1, 23.5) | 1.6 (-0.5, 3.2) |
| LAIV 5–<18 | 600.7 (593.2, 602.7) | 32.8 (29.9, 33.2) | 4.8 (4.2, 4.9) | 516.8 (134.1, 855.6) | 38.2 (1, 71.2) | 5.9 (-2.4, 13) |

**Table S7.** Estimated age-specific impact of LAIV programmes upon hospitalisations, for the Central vaccine coverage and effectiveness scenario. Impact is shown as both percentage averted, and averted events per 100,000 in each age group, for each of the two modelling teams.

| **Age group (years)** | **<1** | **1–<5** | **5–<12** | **12–<18** | **18–<65** | **65–<80** | **80+** | **All** |
|---|---|---|---|---|---|---|---|---|
| ***Percentage reduction*** |  |  |  |  |  |  |  |  |
| *UNSW* |  |  |  |  |  |  |  |  |
| LAIV 5–<12 | 8.5 (7.4, 8.9) | 8.5 (7.5, 8.9) | 41.4 (39.4, 41.8) | 8 (7, 8.4) | 7.8 (6.8, 8.2) | 8.1 (7.1, 8.4) | 8.2 (7.2, 8.5) | 13.1 (12.2, 13.3) |
| LAIV 5–<18 | 15.4 (13.4, 16.3) | 15.5 (13.5, 16.4) | 45.7 (44.1, 46.3) | 45.1 (43.3, 46.1) | 14.8 (12.8, 15.6) | 15.3 (13.3, 16) | 15.7 (13.8, 16.4) | 21.4 (19.6, 21.9) |
| LAIV 2–<5 | 0.6 (0.5, 0.6) | 14.7 (13.6, 15) | 0.5 (0.5, 0.6) | 0.5 (0.4, 0.5) | 0.5 (0.4, 0.5) | 0.5 (0.4, 0.6) | 0.5 (0.4, 0.5) | 2.4 (2.3, 2.4) |
| LAIV 2–<12 | 9.1 (8, 9.5) | 21.9 (21.5, 22) | 41.5 (39.6, 41.9) | 8.6 (7.4, 9) | 8.4 (7.2, 8.8) | 8.7 (7.6, 9) | 8.7 (7.7, 9.1) | 15.3 (14.4, 15.5) |
| LAIV 2–<18 | 16.1 (14, 17) | 27.9 (26.6, 28.1) | 45.9 (44.4, 46.5) | 45.3 (43.6, 46.3) | 15.4 (13.3, 16.2) | 15.9 (13.9, 16.6) | 16.3 (14.3, 17.1) | 23.5 (21.8, 23.9) |
| *UoM* |  |  |  |  |  |  |  |  |
| LAIV 5–<12 | 2.6 (-4.7, 8.5) | 6.1 (-1.1, 11.4) | 45.3 (32.9, 51.4) | 2.2 (-1.9, 5.8) | 2.1 (-4, 7.1) | 4.1 (-3.7, 9.9) | 3.5 (-4.7, 9.5) | 9.4 (2.5, 14.6) |
| LAIV 5–<18 | 7.4 (-16.8, 30.5) | 10.5 (-11.3, 32.3) | 50.3 (29.3, 63.8) | 47.7 (27.5, 61.3) | 8.3 (-11.9, 29.2) | 10.1 (-14.9, 33.7) | 9.8 (-16.5, 33.8) | 17 (-4.1, 37.8) |
| LAIV 2–<5 | 1.4 (0.2, 2) | 19.7 (15.2, 21.9) | 0.8 (0.1, 1.2) | 0.2 (-0.4, 0.5) | 0.7 (-0.2, 1.2) | 0.9 (-0.1, 1.5) | 0.8 (-0.3, 1.4) | 3.3 (2.1, 3.9) |
| LAIV 2–<12 | 4.4 (-3.8, 10.9) | 25.4 (15.3, 30.9) | 46 (33.4, 52.2) | 2.5 (-2, 6.5) | 3 (-3.6, 8.5) | 5.2 (-3.4, 11.5) | 4.6 (-4.4, 11.2) | 12.8 (4.8, 18.2) |
| LAIV 2–<18 | 9.7 (-16.1, 34.6) | 30 (7.6, 48.4) | 51.5 (29.6, 65.7) | 48.3 (27.4, 62.9) | 9.7 (-11.8, 32.8) | 12 (-15, 36.7) | 11.5 (-16.6, 36.6) | 21.2 (-1.4, 41.7) |
| ***Absolute reduction (per 100,000)*** |  |  |  |  |  |  |  |  |
| *UNSW* |  |  |  |  |  |  |  |  |
| LAIV 5–<12 | 32.6 (28.6, 34.1) | 22.2 (19.5, 23.2) | 65.8 (62.7, 66.4) | 5 (4.4, 5.3) | 4.1 (3.6, 4.3) | 8.5 (7.5, 8.9) | 18.5 (16.4, 19.4) | 11.7 (11, 12) |
| LAIV 5–<18 | 59.3 (51.6, 62.7) | 40.4 (35.2, 42.7) | 72.7 (70.2, 73.7) | 28.4 (27.2, 29) | 7.8 (6.7, 8.2) | 16.1 (14.2, 17) | 35.7 (31.5, 37.5) | 19.2 (17.6, 19.6) |
| LAIV 2–<5 | 2.3 (2, 2.4) | 38.4 (35.6, 39) | 0.9 (0.7, 0.9) | 0.3 (0.3, 0.3) | 0.3 (0.2, 0.3) | 0.6 (0.4, 0.6) | 1.2 (0.9, 1.2) | 2.1 (2.1, 2.2) |
| LAIV 2–<12 | 35 (30.7, 36.7) | 57 (55.9, 57.2) | 66 (63, 66.7) | 5.4 (4.7, 5.7) | 4.4 (3.8, 4.6) | 9.1 (8, 9.5) | 19.8 (17.5, 20.7) | 13.7 (12.9, 13.9) |
| LAIV 2–<18 | 62 (53.9, 65.4) | 72.8 (69.4, 73.4) | 73 (70.6, 74) | 28.5 (27.4, 29.1) | 8.1 (7, 8.5) | 16.8 (14.8, 17.7) | 37.1 (32.7, 38.9) | 21.1 (19.6, 21.5) |
| *UoM* |  |  |  |  |  |  |  |  |
| LAIV 5–<12 | 10.4 (-18.6, 34) | 16.1 (-3, 30.4) | 73.1 (53.1, 82.8) | 1.4 (-1.2, 3.7) | 1.1 (-2.1, 3.8) | 4.6 (-4.2, 11.1) | 8.5 (-11.3, 22.7) | 8.7 (2.3, 13.4) |
| LAIV 5–<18 | 29.4 (-66.9, 121.3) | 27.8 (-30, 85.8) | 81.2 (47.3, 102.9) | 30.3 (17.5, 38.9) | 4.4 (-6.4, 15.7) | 11.3 (-16.6, 37.6) | 23.4 (-39.5, 80.9) | 15.7 (-3.8, 34.9) |
| LAIV 2–<5 | 5.6 (0.6, 8.2) | 52.3 (40.4, 58.2) | 1.2 (0.1, 1.9) | 0.1 (-0.2, 0.3) | 0.4 (-0.1, 0.6) | 1 (-0.1, 1.7) | 2 (-0.8, 3.3) | 3 (1.9, 3.6) |
| LAIV 2–<12 | 17.4 (-15, 43.4) | 67.4 (40.6, 82) | 74.3 (53.9, 84.1) | 1.6 (-1.3, 4.1) | 1.6 (-2, 4.6) | 5.8 (-3.8, 12.9) | 11.1 (-10.6, 26.7) | 11.9 (4.5, 16.8) |
| LAIV 2–<18 | 38.7 (-64.3, 137.6) | 79.5 (20.2, 128.4) | 83 (47.8, 106) | 30.7 (17.4, 39.9) | 5.2 (-6.3, 17.6) | 13.4 (-16.7, 41) | 27.5 (-39.8, 87.7) | 19.5 (-1.3, 38.5) |

**Table S8.** Estimated age-specific impact of LAIV programmes upon deaths, for the Central vaccine coverage and effectiveness scenario. Impact is shown as both percentage averted, and averted events per million population in each age group, for each of the two modelling teams.

| **Age group (years)** | **<1** | **1–<5** | **5–<12** | **12–<18** | **18–<65** | **65–<80** | **80+** | **All** |
|---|---|---|---|---|---|---|---|---|
| ***Percentage reduction*** |  |  |  |  |  |  |  |  |
| *UNSW* |  |  |  |  |  |  |  |  |
| LAIV 5–<12 | 8.5 (7.4, 8.9) | 8.5 (7.5, 8.9) | 41.4 (39.4, 41.8) | 8 (7, 8.4) | 7.8 (6.8, 8.2) | 8.1 (7.1, 8.4) | 8.2 (7.2, 8.5) | 8.5 (7.5, 8.9) |
| LAIV 5–<18 | 15.4 (13.4, 16.3) | 15.5 (13.5, 16.4) | 45.7 (44.1, 46.3) | 45.1 (43.3, 46.1) | 14.8 (12.8, 15.6) | 15.3 (13.3, 16) | 15.7 (13.8, 16.4) | 16 (14.1, 16.7) |
| LAIV 2–<5 | 0.6 (0.5, 0.6) | 14.7 (13.6, 15) | 0.5 (0.5, 0.6) | 0.5 (0.4, 0.5) | 0.5 (0.4, 0.5) | 0.5 (0.4, 0.6) | 0.5 (0.4, 0.5) | 0.8 (0.6, 0.8) |
| LAIV 2–<12 | 9.1 (8, 9.5) | 21.9 (21.5, 22) | 41.5 (39.6, 41.9) | 8.6 (7.4, 9) | 8.4 (7.2, 8.8) | 8.7 (7.6, 9) | 8.7 (7.7, 9.1) | 9.3 (8.3, 9.7) |
| LAIV 2–<18 | 16.1 (14, 17) | 27.9 (26.6, 28.1) | 45.9 (44.4, 46.5) | 45.3 (43.6, 46.3) | 15.4 (13.3, 16.3) | 15.9 (13.9, 16.6) | 16.3 (14.3, 17.1) | 16.8 (14.8, 17.5) |
| *UoM* |  |  |  |  |  |  |  |  |
| LAIV 5–<12 | 2.6 (-4.7, 8.5) | 6.1 (-1.1, 11.4) | 45.3 (32.9, 51.4) | 2.2 (-1.9, 5.8) | 2.1 (-4, 7.1) | 4.1 (-3.7, 9.9) | 3.5 (-4.7, 9.5) | 4 (-3.5, 9.6) |
| LAIV 5–<18 | 7.4 (-16.8, 30.5) | 10.5 (-11.3, 32.3) | 50.3 (29.3, 63.8) | 47.7 (27.5, 61.3) | 8.3 (-11.9, 29.2) | 10.1 (-14.9, 33.7) | 9.8 (-16.5, 33.8) | 10.3 (-13.9, 33.2) |
| LAIV 2–<5 | 1.4 (0.2, 2) | 19.7 (15.2, 21.9) | 0.8 (0.1, 1.2) | 0.2 (-0.4, 0.5) | 0.7 (-0.2, 1.2) | 0.9 (-0.1, 1.5) | 0.8 (-0.3, 1.4) | 1.1 (0.1, 1.7) |
| LAIV 2–<12 | 4.4 (-3.8, 10.9) | 25.4 (15.3, 30.9) | 46 (33.4, 52.2) | 2.5 (-2, 6.5) | 3 (-3.6, 8.5) | 5.2 (-3.4, 11.5) | 4.6 (-4.4, 11.2) | 5.3 (-3, 11.6) |
| LAIV 2–<18 | 9.7 (-16.1, 34.6) | 30 (7.6, 48.4) | 51.5 (29.6, 65.7) | 48.3 (27.4, 62.9) | 9.7 (-11.8, 32.8) | 12 (-15, 36.7) | 11.5 (-16.6, 36.6) | 12.3 (-13.7, 36.6) |
| ***Absolute reduction (per million)*** |  |  |  |  |  |  |  |  |
| *UNSW* |  |  |  |  |  |  |  |  |
| LAIV 5–<12 | 0.3 (0.2, 0.3) | 0.5 (0.5, 0.5) | 1.1 (1.1, 1.2) | 0.1 (0.1, 0.1) | 0.5 (0.4, 0.5) | 3.1 (2.8, 3.3) | 13.9 (12.2, 14.5) | 1.4 (1.3, 1.5) |
| LAIV 5–<18 | 0.5 (0.4, 0.5) | 1 (0.8, 1) | 1.3 (1.2, 1.3) | 0.6 (0.6, 0.7) | 0.9 (0.8, 0.9) | 6 (5.2, 6.3) | 26.7 (23.6, 28.1) | 2.7 (2.4, 2.8) |
| LAIV 2–<5 | 0 (0, 0) | 0.9 (0.8, 0.9) | 0 (0, 0) | 0 (0, 0) | 0 (0, 0) | 0.2 (0.2, 0.2) | 0.9 (0.7, 0.9) | 0.1 (0.1, 0.1) |
| LAIV 2–<12 | 0.3 (0.3, 0.3) | 1.3 (1.3, 1.4) | 1.1 (1.1, 1.2) | 0.1 (0.1, 0.1) | 0.5 (0.4, 0.5) | 3.4 (3, 3.5) | 14.9 (13.1, 15.5) | 1.6 (1.4, 1.6) |
| LAIV 2–<18 | 0.5 (0.4, 0.5) | 1.7 (1.6, 1.7) | 1.3 (1.2, 1.3) | 0.6 (0.6, 0.7) | 0.9 (0.8, 1) | 6.2 (5.5, 6.5) | 27.8 (24.5, 29.1) | 2.8 (2.5, 2.9) |
| *UoM* |  |  |  |  |  |  |  |  |
| LAIV 5–<12 | 0.1 (-0.2, 0.3) | 0.4 (-0.1, 0.7) | 1.3 (0.9, 1.4) | 0 (0, 0.1) | 0.1 (-0.2, 0.4) | 1.7 (-1.5, 4.1) | 6.4 (-8.4, 17) | 0.7 (-0.6, 1.7) |
| LAIV 5–<18 | 0.2 (-0.5, 1) | 0.7 (-0.7, 2) | 1.4 (0.8, 1.8) | 0.7 (0.4, 0.9) | 0.5 (-0.7, 1.8) | 4.2 (-6.1, 13.9) | 17.5 (-29.6, 60.6) | 1.8 (-2.4, 5.8) |
| LAIV 2–<5 | 0 (0, 0.1) | 1.2 (1, 1.4) | 0 (0, 0) | 0 (0, 0) | 0 (0, 0.1) | 0.4 (-0.1, 0.6) | 1.5 (-0.6, 2.5) | 0.2 (0, 0.3) |
| LAIV 2–<12 | 0.1 (-0.1, 0.4) | 1.6 (1, 1.9) | 1.3 (0.9, 1.5) | 0 (0, 0.1) | 0.2 (-0.2, 0.5) | 2.1 (-1.4, 4.7) | 8.3 (-8, 20) | 0.9 (-0.5, 2) |
| LAIV 2–<18 | 0.3 (-0.5, 1.1) | 1.9 (0.5, 3) | 1.4 (0.8, 1.8) | 0.7 (0.4, 0.9) | 0.6 (-0.7, 2) | 4.9 (-6.2, 15.1) | 20.6 (-29.8, 65.6) | 2.1 (-2.4, 6.4) |

**Table S9.** Estimated age-specific impact of LAIV programmes upon cases, for the Central vaccine coverage and effectiveness scenario. Impact is shown as both percentage averted, and averted events per 100,000 in each age group, for each of the two modelling teams.

| **Age group (years)** | **<1** | **1–<5** | **5–<12** | **12–<18** | **18–<65** | **65–<80** | **80+** | **All** |
|---|---|---|---|---|---|---|---|---|
| ***Percentage reduction*** |  |  |  |  |  |  |  |  |
| *UNSW* |  |  |  |  |  |  |  |  |
| LAIV 5–<12 | 8.5 (7.4, 8.9) | 8.5 (7.5, 8.9) | 41.4 (39.4, 41.8) | 8 (7, 8.4) | 7.8 (6.8, 8.2) | 8.1 (7.1, 8.4) | 8.2 (7.2, 8.5) | 13.6 (12.6, 13.9) |
| LAIV 5–<18 | 15.4 (13.4, 16.3) | 15.5 (13.5, 16.4) | 45.7 (44.1, 46.3) | 45.1 (43.3, 46.1) | 14.8 (12.7, 15.6) | 15.3 (13.3, 16) | 15.7 (13.8, 16.4) | 24.9 (23.1, 25.3) |
| LAIV 2–<5 | 1.2 (-0.2, 1.3) | 15.1 (14.1, 15.4) | 0.8 (-0.4, 0.9) | 0.6 (-0.6, 0.7) | 0.7 (-0.6, 0.8) | 0.7 (-0.8, 0.8) | 0.6 (-0.9, 0.7) | 1.7 (0.4, 1.8) |
| LAIV 2–<12 | 9.6 (7.5, 10.1) | 22.3 (21.1, 22.4) | 41.6 (39.8, 42) | 8.7 (6.7, 9.2) | 8.5 (6.4, 9) | 8.8 (6.6, 9.2) | 8.8 (6.5, 9.2) | 15.2 (13.2, 15.4) |
| LAIV 2–<18 | 16.6 (13.9, 17.4) | 28.3 (26.6, 28.5) | 46 (44.6, 46.6) | 45.4 (43.7, 46.3) | 15.5 (12.9, 16.3) | 16 (13.3, 16.7) | 16.4 (13.7, 17.1) | 26.4 (24.2, 26.8) |
| *UoM* |  |  |  |  |  |  |  |  |
| LAIV 5–<12 | 2.6 (-4.7, 8.5) | 6.1 (-1.1, 11.4) | 45.3 (32.9, 51.4) | 2.2 (-1.9, 5.8) | 2.1 (-4, 7.1) | 4.1 (-3.7, 9.9) | 3.5 (-4.7, 9.5) | 12.9 (5.9, 17.6) |
| LAIV 5–<18 | 7.4 (-16.8, 30.5) | 10.5 (-11.3, 32.3) | 50.3 (29.3, 63.8) | 47.7 (27.5, 61.3) | 8.3 (-11.9, 29.2) | 10.1 (-14.9, 33.7) | 9.8 (-16.5, 33.8) | 22.9 (2.9, 41.6) |
| LAIV 2–<5 | 1.4 (0.2, 2) | 19.7 (15.2, 21.9) | 0.8 (0.1, 1.2) | 0.2 (-0.4, 0.5) | 0.7 (-0.2, 1.2) | 0.9 (-0.1, 1.5) | 0.8 (-0.3, 1.4) | 2.7 (1.7, 3.3) |
| LAIV 2–<12 | 4.4 (-3.8, 10.9) | 25.4 (15.3, 30.9) | 46 (33.4, 52.2) | 2.5 (-2, 6.5) | 3 (-3.6, 8.5) | 5.2 (-3.4, 11.5) | 4.6 (-4.4, 11.2) | 15.7 (7.7, 20.7) |
| LAIV 2–<18 | 9.7 (-16.1, 34.6) | 30 (7.6, 48.4) | 51.5 (29.6, 65.7) | 48.3 (27.4, 62.9) | 9.7 (-11.8, 32.8) | 12 (-15, 36.7) | 11.5 (-16.6, 36.6) | 26.5 (4.9, 44.6) |
| ***Absolute reduction (per 100,000)*** |  |  |  |  |  |  |  |  |
| *UNSW* |  |  |  |  |  |  |  |  |
| LAIV 5–<12 | 129.8 (120.6, 137) | 186 (173.6, 196.8) | 1189.5 (1139.9, 1196.7) | 242.2 (224, 256.8) | 84.2 (81, 87.9) | 100 (94.3, 104.8) | 60.5 (57.2, 63.4) | 196.8 (191.3, 198.8) |
| LAIV 5–<18 | 237.1 (218.7, 250.5) | 341.3 (313.8, 357.4) | 1317.8 (1277.6, 1327.4) | 1374.7 (1296.6, 1425.9) | 159.6 (150.3, 166.2) | 189.3 (176.7, 198.3) | 116.2 (108.6, 121.6) | 360.5 (344.2, 365.3) |
| LAIV 2–<5 | 18.1 (-2.7, 20.3) | 330.5 (303.7, 340.9) | 23.1 (-13.1, 26) | 19.6 (-19, 21.9) | 7.6 (-7.1, 8.6) | 8.8 (-10.4, 10.2) | 4.4 (-7.3, 5.1) | 24.5 (6.4, 26.3) |
| LAIV 2–<12 | 148.6 (119.1, 155.4) | 490.5 (467.2, 503.5) | 1199.1 (1150.3, 1204.9) | 262.7 (211.9, 276.6) | 92.5 (75.4, 96.5) | 109 (85.8, 114.4) | 65.1 (51.1, 68.3) | 218.9 (202.2, 221) |
| LAIV 2–<18 | 255 (219.6, 268.9) | 623.6 (600.1, 634.4) | 1327.5 (1291.4, 1335.5) | 1382.8 (1308.1, 1432.6) | 167.9 (150, 173.9) | 198.8 (173.4, 207.2) | 121.2 (106.1, 126.1) | 380.8 (367.5, 384.8) |
| *UoM* |  |  |  |  |  |  |  |  |
| LAIV 5–<12 | 38.3 (-68.5, 125.5) | 150.8 (-28, 284.3) | 1356.4 (985.5, 1536) | 35.2 (-30.9, 94) | 16.2 (-31.2, 55.9) | 21.2 (-19, 50.8) | 23.3 (-30.8, 62.3) | 139.1 (63.2, 190) |
| LAIV 5–<18 | 108.6 (-247, 447.7) | 260.2 (-281, 803.1) | 1505.7 (876.3, 1907.4) | 771.8 (444.5, 990.2) | 64.9 (-93.9, 229.5) | 51.6 (-75.9, 172.2) | 64.1 (-108.1, 221.6) | 247.1 (31.1, 447.6) |
| LAIV 2–<5 | 20.7 (2.3, 30.1) | 490 (378.1, 545.2) | 22.7 (1.7, 34.7) | 3.4 (-6.1, 8.8) | 5.7 (-1.2, 9.5) | 4.7 (-0.7, 7.7) | 5.6 (-2.2, 9.1) | 29.1 (18.1, 35) |
| LAIV 2–<12 | 64.1 (-55.2, 160.3) | 630.7 (379.8, 767.2) | 1377.3 (999.6, 1560.4) | 40.6 (-32.8, 105.6) | 23.7 (-28.7, 66.9) | 26.6 (-17.6, 58.9) | 30.3 (-29.1, 73.2) | 168.8 (82.6, 222.5) |
| LAIV 2–<18 | 142.9 (-237.2, 507.7) | 744.4 (189.1, 1202) | 1540 (886.6, 1966.6) | 781.5 (442.5, 1017) | 76.4 (-92.6, 257.5) | 61.3 (-76.5, 187.5) | 75.3 (-108.9, 240) | 285.9 (52.6, 480.7) |

**Table S10.** Estimated age-specific impact of LAIV programmes upon infections, for the Central vaccine coverage and effectiveness scenario. Impact is shown as both percentage averted, and averted events per 100,000 in each age group, for each of the two modelling teams.

| **Age group (years)** | **<1** | **1–<5** | **5–<12** | **12–<18** | **18–<65** | **65–<80** | **80+** | **All** |
|---|---|---|---|---|---|---|---|---|
| ***Percentage reduction*** |  |  |  |  |  |  |  |  |
| *UNSW* |  |  |  |  |  |  |  |  |
| LAIV 5–<12 | 9 (7, 9) | 9 (8, 9) | 37 (35, 37) | 8 (7, 8) | 8 (7, 8) | 8 (7, 8) | 8 (7, 9) | 11 (10, 11) |
| LAIV 5–<18 | 15 (13, 16) | 16 (14, 16) | 42 (40, 42) | 41 (39, 42) | 15 (13, 16) | 15 (13, 16) | 16 (14, 17) | 20 (18, 20) |
| LAIV 2–<5 | 1 (0, 1) | 13 (12, 14) | 1 (0, 1) | 1 (-1, 1) | 1 (-1, 1) | 1 (-1, 1) | 1 (-1, 1) | 1 (0, 1) |
| LAIV 2–<12 | 10 (8, 10) | 21 (19, 21) | 37 (36, 38) | 9 (7, 9) | 9 (6, 9) | 9 (7, 9) | 9 (7, 9) | 12 (10, 12) |
| LAIV 2–<18 | 17 (14, 17) | 27 (25, 27) | 42 (41, 43) | 41 (40, 42) | 16 (13, 16) | 16 (13, 17) | 16 (14, 17) | 21 (19, 22) |
| *UoM* |  |  |  |  |  |  |  |  |
| LAIV 5–<12 | 3 (-5, 9) | 6 (-1, 11) | 41 (27, 48) | 2 (-2, 6) | 2 (-4, 7) | 4 (-4, 10) | 3 (-5, 9) | 7 (0, 12) |
| LAIV 5–<18 | 7 (-17, 31) | 10 (-12, 32) | 47 (23, 61) | 44 (21, 59) | 8 (-12, 29) | 10 (-16, 33) | 9 (-18, 33) | 17 (-4, 37) |
| LAIV 2–<5 | 1 (0, 2) | 18 (13, 21) | 1 (0, 1) | 0 (0, 1) | 1 (0, 1) | 1 (0, 2) | 1 (0, 1) | 1 (1, 2) |
| LAIV 2–<12 | 4 (-4, 11) | 24 (13, 30) | 42 (28, 49) | 3 (-2, 7) | 3 (-4, 8) | 5 (-4, 11) | 4 (-5, 11) | 8 (1, 14) |
| LAIV 2–<18 | 10 (-16, 35) | 29 (5, 47) | 48 (24, 63) | 45 (21, 60) | 10 (-12, 33) | 12 (-16, 37) | 11 (-18, 37) | 20 (-3, 39) |
| ***Absolute reduction (per 100,000)*** |  |  |  |  |  |  |  |  |
| *UNSW* |  |  |  |  |  |  |  |  |
| LAIV 5–<12 | 609 (554, 634) | 871 (800, 903) | 4989 (4654, 5172) | 1142 (1094, 1200) | 1050 (1009, 1097) | 506 (483, 529) | 307 (292, 320) | 1283 (1242, 1307) |
| LAIV 5–<18 | 1107 (1025, 1146) | 1583 (1482, 1641) | 5664 (5354, 5839) | 5901 (5628, 5997) | 1991 (1874, 2073) | 959 (921, 990) | 589 (567, 607) | 2394 (2317, 2411) |
| LAIV 2–<5 | 84 (-11, 96) | 1359 (1196, 1427) | 111 (-61, 126) | 93 (-90, 106) | 95 (-85, 107) | 45 (-50, 51) | 22 (-36, 26) | 143 (-10, 158) |
| LAIV 2–<12 | 694 (565, 731) | 2124 (1946, 2231) | 5072 (4721, 5212) | 1242 (1021, 1295) | 1154 (941, 1205) | 554 (448, 575) | 331 (267, 344) | 1425 (1270, 1455) |
| LAIV 2–<18 | 1189 (1041, 1232) | 2754 (2573, 2859) | 5743 (5423, 5887) | 5965 (5715, 6062) | 2094 (1869, 2168) | 1009 (900, 1043) | 614 (552, 635) | 2515 (2387, 2553) |
| *UoM* |  |  |  |  |  |  |  |  |
| LAIV 5–<12 | 612 (-1263, 1715) | 2068 (-461, 3428) | 19611 (13281, 22656) | 1254 (-1281, 3110) | 767 (-1809, 2395) | 660 (-819, 1400) | 391 (-681, 923) | 2561 (161, 3854) |
| LAIV 5–<18 | 1668 (-4711, 6002) | 3471 (-4480, 9301) | 22764 (12352, 27318) | 25022 (13231, 30681) | 3159 (-5534, 9844) | 1728 (-3276, 4699) | 1151 (-2508, 3212) | 6115 (-1532, 11584) |
| LAIV 2–<5 | 306 (34, 418) | 5769 (2996, 6871) | 379 (27, 550) | 120 (-233, 306) | 271 (-75, 426) | 148 (-33, 216) | 92 (-52, 136) | 503 (194, 633) |
| LAIV 2–<12 | 996 (-1053, 2160) | 7692 (4576, 8980) | 19926 (13689, 23046) | 1423 (-1342, 3443) | 1143 (-1686, 2853) | 839 (-786, 1686) | 487 (-678, 1111) | 3102 (484, 4564) |
| LAIV 2–<18 | 2204 (-4539, 6639) | 9140 (1786, 13478) | 23255 (12599, 28169) | 25170 (13197, 31189) | 3795 (-5554, 10749) | 2037 (-3260, 5053) | 1325 (-2513, 3454) | 6904 (-1190, 12800) |

**Table S11:** Summary of features of the two dynamic influenza transmission models.

|  | **University of Melbourne** | **UNSW Sydney** |
|---|---|---|
| Model name | UoM | UNSW |
| Model type and compartmental structure | Stochastic, compartmental, age-stratified SIR (Figure S4) | Deterministic, compartmental, age-stratified SEEIR (Figure S5) |
| **Demographic assumptions** |  |  |
| Population size | Population size of 1 million used for simulations |  |
| Age stratification<br>Note: Modelled scenarios without preschool LAIV aggregate the <1 and 2–<5 age groups in the underlying model. | 8 groups in model: <12M, 1–<2, 2–<5, 5–<12, 12–<18, 18–<65, 65–<80, 80+ | 10 groups in model: 0–<6M, 6–<12M, 1–<2, 2–<5, 5–<12, 12–<18, 18–<50, 50–<65, 65–<80, 80+ |
| Age distribution (Age groups in years: <1, 1–<2, 2–<5, 5–<12, 12–<18, 18–<65, 65–<80, 80+) |  |  |
| Births and deaths | No births or deaths. No age progression. | No births or deaths. No age progression. |
| Contact matrix |  |  |
| Contact matrix source | Derived from the POLYMOD survey [42], adjusted to Australian population using the R package conmat [77]. | Derived from the POLYMOD survey, using the R package socialmixr for the UK setting [42]. |
| **Epidemiological assumptions (including heterogeneities)** |  |  |
| Mean latent period | 0 days (no latent period) | 1 day [78] |
| Mean infectious period | 3 days | 2.3 days [78] |
| Seasonality (temperate and equatorial zones) | Time-varying transmission rate with parameters describing amplitude of seasonality and timing of peak in transmission sampled as part of model calibration. | Temperate, with amplitude of seasonality estimated as part of model calibration (with prior in range 0.02–0.09). |
|  | **University of Melbourne** | **UNSW Sydney** |
| Waning immunity following infection | Waning of prior immunity (infection- and vaccine-induced) assumed within the simulation period. Rate of waning is sampled as part of model calibration. | No waning assumed within the simulation period. |
| Behaviour | Assumed social mixing as above and fixed through time. | Assumed social mixing as above and fixed through time. |
| Prior immunity | A fraction of the population is assumed to have prior immunity with reduced susceptibility to infection. Additional compartments are included in the model to describe both susceptible individuals with prior immunity and vac-cinated individuals with prior immunity. Reductions in susceptibility and the fraction of the population with prior immunity are sampled as part of model calibration. | Modelled as a relative reduction in susceptibility to infection that increases linearly by age from 0 at birth to 0.21 at age 18 years (and older). Maximum value of 0.21 is informed by Hill et al. 2019 [79]. |
| **Parameterisation and calibration** |  |  |
| Overall approach | Used a combination of Latin Hypercube Sampling and Approximate Bayesian Computation (ABC). For the ABC step, simulation outputs were compared to three observed epidemic targets: the population level infection attack rate (10–45%), epidemic peak timing (day 147–289), and seasonal vaccine effec-tiveness against infection (38–50%). All targets were specified as a range within which a simulation’s output needed to fall for that simulation (and hence its parameters) to be accepted. | Calibration procedure used maximum likelihood to simultaneously vary the transmission, timing, and seasonality parameters, to align the mod-elled cases with the NNDSS data for each age group and year. This was repeated for 40 combinations of parameters for initial fraction with prior immunity and initial fraction infected. The relationship between infections and cases was estimated using FluTracking data, and between infections and hospitalisations using age-specific influenza hospitalisation rates. |
| Initial fraction with prior immunity | Chosen to be constant across all age groups. Value itself is randomly sampled from within prior range (0.2–0.8) to meet ABC target criteria. | Varied systematically as part of calibration procedure: [0.05, 0.15, 0.25, 0.35, 0.45, 0.55, 0.65, 0.75], distributed proportionally by age. |
| Initial fraction infected | The initial fraction infected is zero. The system is seeded by a constant external force of infection. | Varied systematically: [1e-8, 1e-7, 1e-6, 1e-5, 1e-4] in age group 18–49. |
| Basic reproduction number (*R*<sub>0</sub>) | Model parameter governing average transmission probability per contact ran-domly sampled from prior range selected to achieve *R*<sub>0</sub> of approximately 1.5–2.3. | *R*<sub>0</sub> was fitted as part of the model calibration procedure and was in the range 1.58–2.34. |
| Peak timing | Model parameters calibrated to achieve ABC target range of peak timing within day 147 and 289 of simulation. The 95% Confidence Interval for peak timing in influenza case data across seasonal jurisdictions (excluding the NT). | Estimated as part of model calibration across range 156 to 342 days. |
| Parameterisation of infection incidence | Model parameters calibrated to achieve ABC target range of an infection attack rate between 10% and 45% [22, 23]. | In the absence of LAIV, infection incidence is calculated based on the incidence of notified cases. |
| Parameterisation of case incidence | The baseline scenario outcome (total infections by age group) of each (accepted) parameter vector from the ABC step was linked to an age group-specific case rate (per 100,000 population) from nationally aggregated NNDSS data for 2023 (since AIHW data were provided for 2023). A case ascertainment rate (CAR) by age group was then calculated for each param-eter vector and used to determine the case outcome from each scenario’s infection outcome. | Cases are calculated as infections scaled by the probability of an infection being symptomatic (81%) [43], and the probability of being tested (health-seeking). Healthseeking behaviour was estimated using FluTracking data. Weekly modelled cases were calibrated to age-specific influenza notifications, aggregated at the national level, for the years 2015–2019 and 2022–2025. As part of the fitting procedure, parameters determining the level of transmis-sion, seasonality in transmission and age-specific health seeking behaviour were fitted using maximum likelihood. |
| Estimation of influenza hospitali-sation rates | The baseline scenario outcome (total infections by age group) of each (accepted) parameter vector from the ABC step was linked to the age group-specific hospitalisation rate (per 100,000 population) from nation-ally aggregated AIHW data for 2023 (Figure S2). A hospitalisation infection rate (IHR) by age group was then calculated for each parameter vector and used to determine the hospitalisation outcome from each scenario’s infection outcome. | The age-specific hospitalisations per 100,000 population were obtained from the nationally aggregated AIHW data for 2023 (Figure S2). The mod-elled attack rate was used to calculate the age-specific hospitalisations per infection, using the age group-specific hospitalisation rate (per 100,000 population) from nationally aggregated AIHW data for 2023 (Figure S2). |
| Estimation of influenza death rates | The baseline scenario outcome (total infections by age group) of each (accepted) parameter vector from the ABC step was linked to an age group-specific influenza death rate (per 100,000 population), which was derived from ABS influenza mortality data for 2023 and estimated influenza deaths in children reported in McRae et al. 2025 [41] (Figure S3). A mortality infection rate by age group was then calculated for each parameter vector and used to determine the mortality outcome from each scenario’s infection outcome. | The age-specific deaths per 100,000 population were obtained from the ABS influenza mortality data for 2023 and estimated influenza deaths in children reported in McRae et al. 2025 [41] (Figure S3). The modelled attack rate was used to calculate the age-specific deaths per infection. |
| Vaccine assumptions (coverage, rollout, and efficacy) | See Tables 3 and S5, and Figure S1. |  |
| Implementing vaccine effi-cacy/effectiveness (VE) in model | VE against infection was implemented by reducing susceptibility to infection among vaccinated individuals, with model parameters representing reductions in susceptibility randomly sampled from prior ranges to achieve ABC cali-bration targets. VE for IIV against infection was included as an ABC target (38–50%). VE for IIV was thus calculated in all baseline simulations and only parameters that matched the target VE were accepted. VE for LAIV scenar-ios were similarly implemented and calibrated via an additional ABC step (targeting VEs for Pessimistic, Pessimistic-Central, Central and Optimistic scenario assumptions) before scenario trajectories were simulated. | Central value was used for all three vaccine endpoints. VE against infec-tion was implemented by reducing susceptibility to infection. VE against symptomatic infection was implemented as an additional reduction in risk of symptomatic disease (∼20%) in those who are infected. VE against hospital-isation was implemented as an additional reduction in risk of hospitalisation (∼20%) in those infected. |
| Start time and frequency of vaccination | See Figure S1. |  |
| Lag time between vaccine delivery and protection | None | 2 weeks |
| **Model outputs** |  |  |
| Simulation timeframe | 1 January to 31 December (365 days) | 1 January to 31 December (365 days) |
| Outcomes generated | Daily infections, cases, hospitalisations, deaths, and vaccine doses delivered for each age group (<1, 1–<5, 5–<12, 12–<18, 18–<65, 65–<80, 80+) | Daily infections, cases, hospitalisations, deaths, and vaccine doses delivered for each age group (<1, 1–<5, 5–<12, 12–<18, 18–<65, 65–<80, 80+) |

